# *RAB29* p.Arg175Lys in Parkinson’s disease

**DOI:** 10.64898/2026.12.02.26368190

**Authors:** Carolin Gabbert, Jordan Follett, Konstantin Senkevich, Liam Eade, Azlina Ahmad-Annuar, Roy Alcalay, Peter Bauer, Christian Beetz, Tushar Bhangale, Cornelis Blauwendraat, Roberta Bovenzi, Norbert Brüggemann, Valerio Carelli, Bruce Chase, Allison A. Dilliott, Paola Dimartino, Anton Emelyanov, Zih-Hua Fang, Alessia Fiorentino, Brian Fiske, Ziv Gan-Or, Lior Greenbaum, Emil K. Gustavsson, Tobias Haack, Sharon Hassin-Baer, Peter Heutink, Henry Houlden, Rauan Kaiyrzhanov, Teresa Kleinz, Rejko Krüger, Shen-Yang Lim, Katerina Markopoulou, Niccolo E. Mencacci, Meret Möller, Huw R. Morris, Alyssa O’Grady, Lukas Pavelka, Sofya Pchelina, Mandy Radefeldt, Aleksandar Rakovic, Susen Schaake, Morvarid Ghamgosar Shahkhali, Manu Sharma, Todd Sherer, Andrew Singleton, Marc Sturm, Ai Huey Tan, Yi Wen Tay, Enza-Maria Valente, Dario R. Alessi, Matthew Farrer, Christine Klein, Joanne Trinh, The Global Parkinson’s Genetics Program (GP2)

## Abstract

**Importance:** RAB GTPases have recently emerged as contributors to Parkinson’s disease (PD) through the discovery of *RAB32* p.Ser71Arg, highlighting vesicular trafficking and LRRK2 signaling as key pathogenic pathways.

**Objective:** To determine whether additional rare coding variants in the RAB GTPase genes (*RAB32*, *RAB29*, and *RAB38)* may be associated with PD risk.

**Design:** Cross-sectional assessment of rare pathogenic variants in *RAB29*, *RAB32*, and *RAB38*, using whole-genome sequencing (WGS), followed by a targeted screening of additional study groups, and mechanistic investigations of their cellular effects.

**Setting:** The study was conducted across nine study groups comprising centers, biobanks, and cohorts worldwide, including the Global Parkinson’s Genetics Program (GP2), UK Biobank, McGill University, the University of Tübingen, Centogene, Genentech, Institute for Clinical Research on Cancers and Blood (IRCCS) Mondino Foundation of Pavia, IRCCS Istituto delle Scienze Neurologiche di Bologna, and University of Lübeck.

**Participants:** Participants included individuals with PD, healthy controls, unaffected family members, and individuals with other neurological disorders, including those with Multiple System Atrophy (MSA), Lewy Body Dementia (LBD), and Progressive Supranuclear Palsy (PSP) from 11 genetic ancestries.

**Main Outcomes and Measures:** Association of rare, pathogenic variants in *RAB32*, *RAB29*, and *RAB38* with PD risk.

**Results:** The PD-associated *RAB32* p.Ser71Arg variant was the most frequently identified, followed by the *RAB29* p.Arg175Lys variant. The latter was found in 16 unrelated European ancestry individuals with PD (2.1x10^-4^) within GP2, one unaffected family member, and two controls (5.7x10^-5^). In total, we identified 81 carriers of *RAB29* p.Arg175Lys across 950,041 individuals from nine independent study groups. In the grouped random-effects meta-analysis, *RAB29* p.Arg175Lys was associated with increased PD risk (OR=3.53, 95% CI=1.48-8.44, p=0.0247). Functional assays in patient-derived fibroblasts carrying p.Arg175Lys displayed a modest increase in LRRK2-dependent RAB10 phosphorylation and lysosomal enlargement relative to WT cells. This was partially rescued with an LRRK2 inhibitor.

**Conclusions and Relevance:** Our study expands the genetic landscape of RAB GTPases in PD by identifying *RAB29* p.Arg175Lys as a candidate PD risk variant, while providing support for the importance of *RAB32* p.Ser71Arg.

These findings highlight the involvement of the LRRK2-RAB signaling axis in PD pathogenesis and its potential therapeutic relevance.

## Background

Parkinson’s disease (PD) is a highly complex and clinically heterogeneous neurodegenerative disorder characterized by bradykinesia, rigidity, and rest tremor^1,2^. Recently, *RAB32* has emerged as a novel PD-associated gene through the discovery of *RAB32* p.Ser71Arg^3,4^. Through coordinated recruitment of effector proteins, RAB GTPases orchestrate vesicle budding, transport, and fusion events across diverse cellular compartments. Intracellular membrane trafficking, endolysosomal dynamics, and autophagy are central disease mechanisms^5^. *RAB32* p.Ser71Arg pathogenic variant segregates in familial late-onset PD and enhances LRRK2 kinase activity, as evidenced by increased phosphorylation of LRRK2 direct substrate RAB10 and increased LRRK2 autophosphorylation at Ser1292^3^. In addition to RAB32, several Rab GTPases interact with the same region of LRRK2, termed ARM Rab-binding site 1. RAB29 (formerly known as RAB7L1), which belongs to the RAB32 subfamily of small GTPases together with RAB38^6^, lies within an associated PD locus. Together with four other genes, it is located within the PARK16 risk locus, which has been nominated in multiple genome-wide association studies (GWAS)^7–10^, including the latest European GWAS^11^. Mechanistic analyses demonstrate that RAB29 directly recruits LRRK2 to the Golgi, thereby stimulating LRRK2 kinase activity and downstream RAB phosphorylation^12^. Rab29 knockdown has further been shown to lead to a significant increase in Rab32 and Rab38 gene expression in a murine cell line^13^.

Within this emerging framework, the discovery of *RAB32* as a PD gene highlights the critical role of genetic variation disrupting RAB-dependent pathways critical for neuronal integrity. Variants in *RAB32* and related GTPase genes, such as *RAB29* and *RAB38*, may impair their interaction with LRRK2 signaling and other vesicular trafficking networks, compromising cellular homeostasis. Elucidating how these genetic alterations intersect with shared molecular pathways is essential for understanding mechanisms of dopaminergic neurodegeneration and may reveal targets for therapeutic intervention across both familial and sporadic forms of PD. Given the role of RAB29 in stimulating LRRK2 kinase activity and LRRK2-mediated RAB10 phosphorylation, investigating the LRRK2-RAB mechanistic axis has valuable therapeutic potential. The LRRK2 Investigative

Therapeutics Exchange (LITE) provides an opportunity to further investigate these pathways and assess their potential as therapeutic targets^14^.

In the present study, we hypothesized that additional variants in the RAB GTPase genes *RAB32*, *RAB29*, and *RAB38* may be associated with the risk of developing PD.

## Methods

### Discovery dataset

Whole-genome sequencing (WGS) data were obtained from release 12 (R12, https://doi.org/10.5281/zenodo.20932193) of the Global Parkinson’s Genetics Program (GP2). The discovery dataset comprised 37,104 patients with PD (mean age: 64.6 years; mean age at onset: 56.3 years), 15,825 healthy controls without neurodegenerative disorders (mean age: 61.7 years), and 10,343 individuals with other neurodegenerative or movement disorders, or unaffected PD family members (mean age: 64.6 years), representing eleven distinct genetic ancestries (Please see Supplementary Text for details, Supplementary Table S1).

### GP2 genotype array data and imputed *RAB29* p.Arg175Lys variant

Imputed NeuroBooster array (NBA) genotype data from R12 within GP2^15^ were investigated for the *RAB29* p.Arg175Lys variant (imputation quality score: R^2^=0.76). The array genotype cohort comprised 64,227 patients with PD, 33,424 healthy controls without neurodegenerative disorders, and 27,291 individuals with other neurodegenerative or movement disorders (Details in Supplementary Text, Supplementary Table S2).

### Meta-analysis across groups

Additional study groups were screened for the *RAB29* p.Arg175Lys variant to identify additional variant carriers. In total, more than 950,000 individuals were assessed for the presence of this variant.

For the individual group analysis, the association between variant carrier status and PD was assessed in each study group using Fisher’s exact test. Odds ratios (ORs), 95% confidence intervals (CIs), and two-sided p-values were calculated. In a pooled Firth-penalized logistic regression analysis, adjusting for database, ORs, 95% CIs, and two-sided p-values were calculated. A random-effects meta-analysis was conducted using a grouped approach (GP2, biobanks, and clinical cohorts) with restricted maximum likelihood (REML) to estimate between-group variance (Details in Supplementary Text).

### *RAB29* p.Arg175Lys and known *RAB29* GWAS loci

We applied multiple logistic regression analyses on *RAB29* p.Arg175Lys and an established GWAS risk variant, rs708723^11^, while disease status (PD versus control) was used as the dependent variable. At the same time, genetic variants were included either individually, as additive or interaction terms, or jointly within the same model as covariates. Regression coefficients (β), standard errors (SE), and corresponding p-values were reported (Details in Supplementary Text).

### Rare variant burden analysis in *RAB29*, *RAB32*, and *RAB38*

Rare-variant burden analyses were performed using WGS data from GP2 R12. Only the top three ancestry groups with ≥50% estimated power were retained: African (AFR; 71%), East Asian (EAS; 50.4%), and European (EUR; 96%). Gene-based association testing was performed using SKAT-O implemented in RVTests (Details in Supplementary Text, Supplementary Table S3).

### Mechanistic studies

#### Cell Culture, Transfection, and Lysis, Immunoblotting

HEK293 *LRRK2* KO cells were grown. Briefly, the cells were cultured in 6 cm plates until they reached 60−70% confluency. LRRK2 and Rab plasmids were introduced to the culture. Lysates were supplemented with LDS (1x) and BME (1.25% v/v), loaded onto NuPage 4-12% Bis-Tris gels (Invitrogen), and run with MOPS buffer and washed (Details in Supplementary Text).

#### Fibroblasts, Immunofluorescence, antibodies, DQ red BSA assay, and confocal microscopy

Fibroblasts from two *RAB29* p.Arg175Lys variant carriers and two unaffected family members who did not carry the variant were used to investigate the levels of phosphorylated RAB10. Fibroblasts grown on GelTrex-coated coverslips were fixed in 4% PFA and permeabilized with 0.1% Triton X-100. They were then immunostained overnight at 4 °C, followed by Alexa Fluor secondary antibodies and DAPI. To measure lysosomal proteolysis, separate cultures were incubated with 10 μg/mL DQ Red BSA in 1% FBS medium for 18 h, then fixed and imaged within 24 h. For Western blotting, fibroblasts were lysed in Cell Signaling lysis buffer with protease and phosphatase inhibitors, and the lysates were probed for LRRK2, pS935-LRRK2, pT73-RAB10, RAB10, and GAPDH (Details in Supplementary Text).

## Results

### *RAB32* p.Ser71Arg and *RAB29* p.Arg175Lys detected as most frequent coding variants in PD

Within the GP2 WGS R12 discovery dataset, 113 rare non-synonymous variants that were more frequently found among patients with PD compared to healthy controls and individuals with other diseases were identified across *RAB29* (N=9), *RAB32* (N=54), and *RAB38* (N=50) (Table 1, Supplementary Table S4). Among all identified PD enriched variants, *RAB32* p.Ser71Arg was the most frequently observed, detected in 35 unrelated patients with PD as well as four additional affected relatives (39/37,104 patients with PD, 1.1x10^-3^). Most variant carriers were of European genetic ancestry (N=31), followed by Middle Eastern (N=6), Central Asian (N=1), and Complex Admixed ancestry (N=1). The mean AAO among *RAB32* p.Ser71Arg carriers was 53 years (range: 8–75 years). A positive family history of PD was reported in 24 patients. Several carriers and pedigrees have been described previously^3,4^, including seven families reported by our group^16^.

**Table 1.**
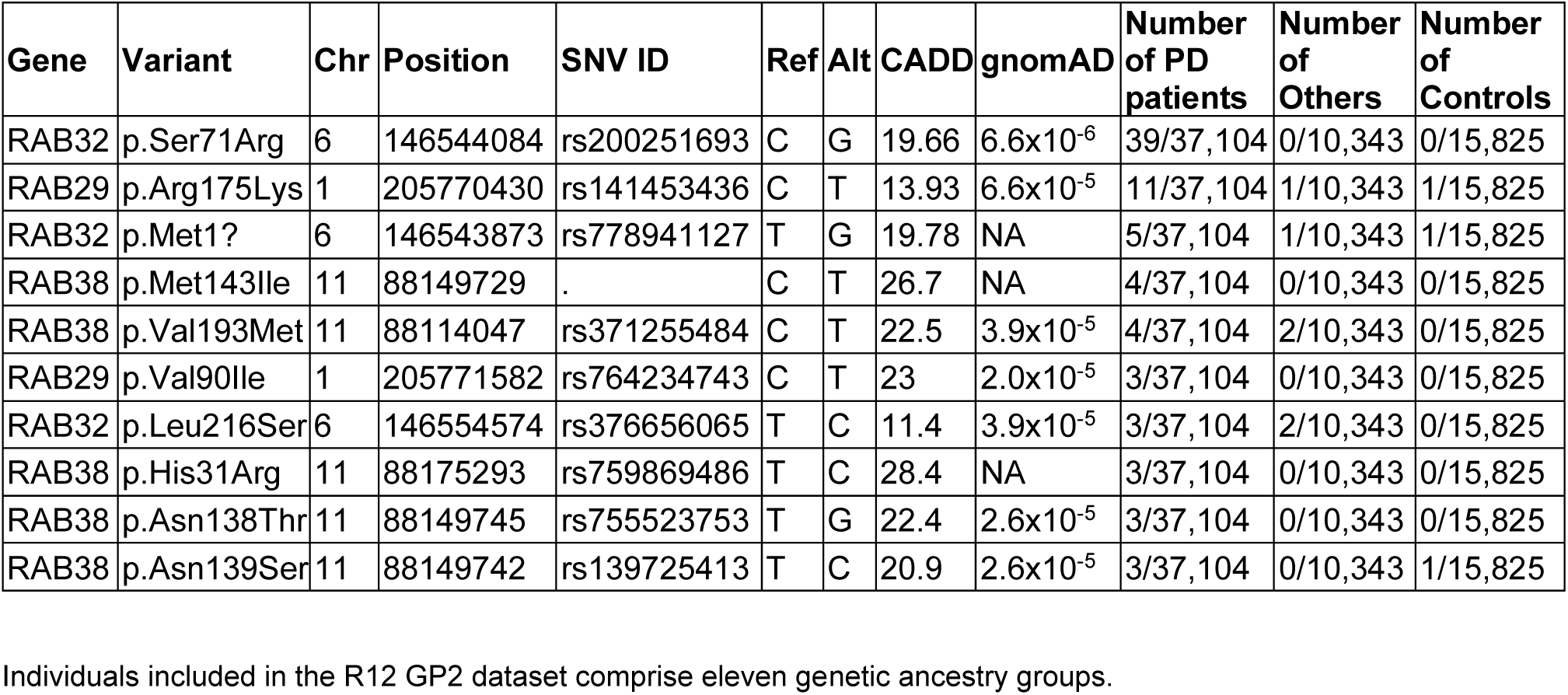
Rare non-synonymous variants in *RAB29*, *RAB32*, and *RAB38* identified in ≥3 patients with PD in the GP2 WGS R12 dataset.

The second most frequently identified variant was *RAB29* p.Arg175Lys, detected in 11 unrelated patients with PD, one additional relative, and one healthy individual (Supplementary Table S5). All identified carriers were of European genetic ancestry. Four individuals reported a positive family history of PD. The mean AAO among *RAB29* p.Arg175Lys carriers within the discovery dataset was 60 years (range: 44–72 years). Given that the next most frequently observed variant was identified in only five patients with PD, *RAB29* p.Arg175Lys was selected for further investigation.

Subsequently, the imputed genotyping cohort within GP2 was screened for the *RAB29* p.Arg175Lys variant. Six additional European carriers (five patients with PD and one healthy control) of the *RAB29* p.Arg175Lys variant with a mean AAO of 63 years (range: 49-75) were identified (Supplementary Table S5 and S6).

### *RAB29* p.Arg175Lys variant associated with PD risk in meta-analysis across European groups

In addition to the GP2 WGS and genotyping data, study groups from UK Biobank, McGill University, the Center for Genetic Epidemiology Tübingen, Centogene, the Institute for Clinical Research on Cancers and Blood (IRCCS) Mondino Foundation of Pavia, the IRCCS Istituto delle Scienze Neurologiche di Bologna, and the University of Lübeck were screened for the *RAB29* p.Arg175Lys variant to identify additional variant carriers. Overall, more than 950,000 individuals were screened, of which 81 variant carriers were identified (24/98,200 patients with PD (2.4x10^-4^), 17/401,024 healthy controls without a known PD diagnosis (4.2x10^-5^), 5/185,085 individuals with other diagnoses or unaffected family members (2.7x10^-5^), as well as 35/265,732 mixed cohorts with both healthy individuals and participants with other diagnoses (Supplementary Table S7).

Pooled analysis and meta-analyses were performed to evaluate the association between *RAB29* p.Arg175Lys variant carrier status and PD risk across study groups. The analysis included 72,917 individuals with PD and 380,398 non-PD individuals of European ancestry after excluding potential duplicates, proxies, and patients with other neurological diagnoses. Overall, the variant was identified in 24 individuals with PD and 27 non-PD individuals (Supplementary Table S8).

In the pooled Firth penalized logistic regression model, which adjusted for database, *RAB29* p.Arg175Lys carrier status was significantly associated with increased odds of PD (OR=2.46, 95% CI=1.12-5.56, p=0.0243) (Figure 1, Supplementary Table S8).

**Figure 1.**
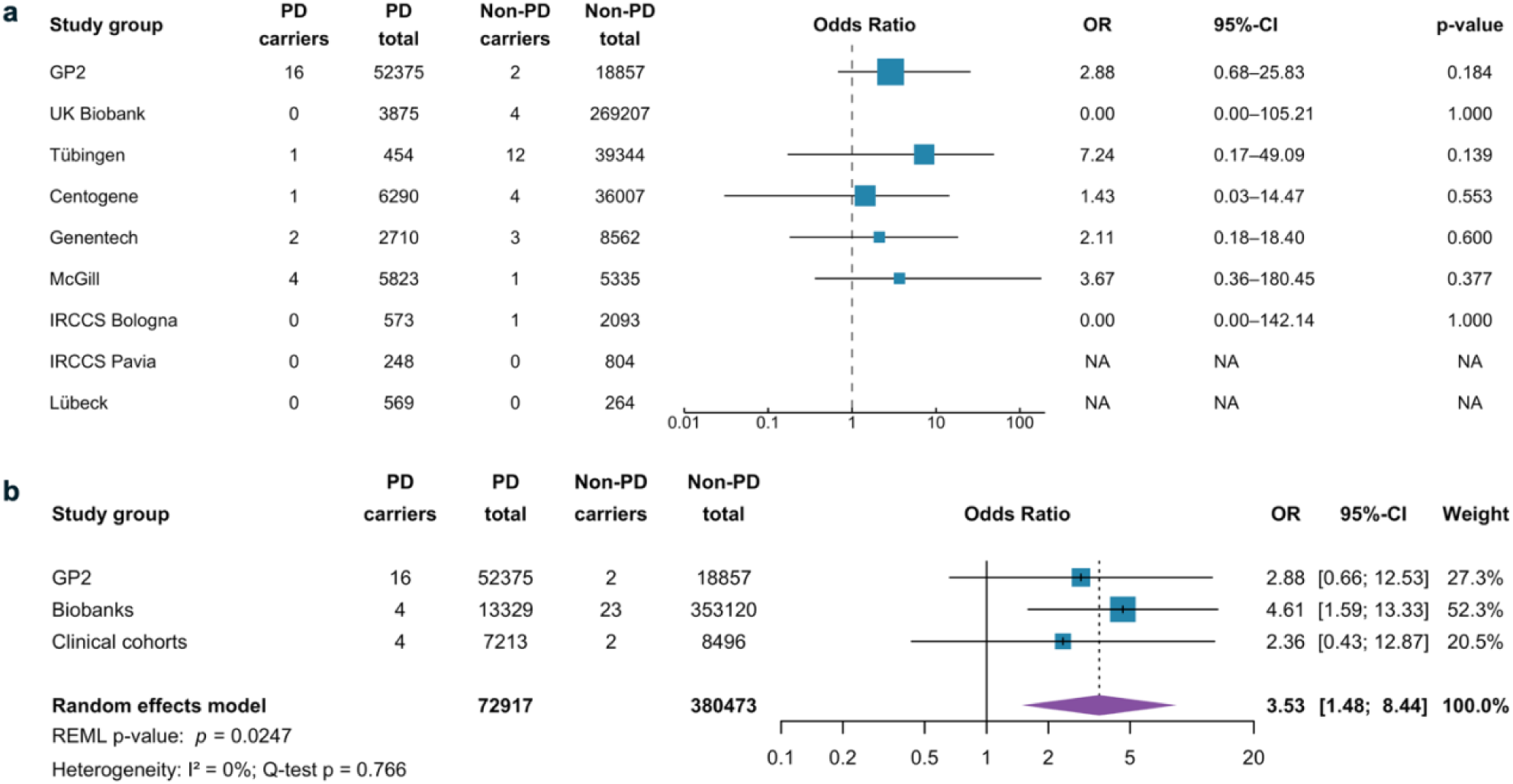
Forest plots of the association between the *RAB29* p.Arg175Lys variant and Parkinson’s disease across study groups. (a) Individual study group analyses comparing the frequency of *RAB29* p.Arg175Lys variant carriers among individuals with Parkinson’s disease (PD) and non-PD individuals. Odds ratios (ORs) and 95% confidence intervals (CIs) were estimated for each study group using Fisher’s exact test. (b) Grouped analysis combining study groups into three categories (GP2, biobanks, and clinical cohorts), followed by a random-effects meta-analysis to estimate the pooled association between variant carrier status and PD. Squares represent OR estimates, with their size proportional to the weight of each study or group; horizontal lines indicate 95% CIs. Diamonds represent pooled OR estimates and their 95% CIs.

To assess the robustness of this association, we performed a sensitivity meta-analysis combining the studies into three groups: GP2, biobanks, and additional clinical cohorts. The random-effects model, using REML to estimate between-group variance, yielded a similar result (OR=3.53, 95% CI=1.48-8.44, p=0.0247) (Figure 1, Supplementary Table S9). No evidence of heterogeneity was observed between groups (Q=0.53, p=0.7660, I^2^=0%, τ^2^=0). However, a wide confidence interval for I^2^ (95% CI 0–89.6%) indicates considerable uncertainty regarding the between-group heterogeneity.

### *RAB29* p.Arg175Lys is independent of previous GWAS signals

*RAB29* has previously been associated with PD risk in multiple GWAS. To assess whether the *RAB29* p.Arg175Lys variant is tagging established GWAS regions within the *RAB29* locus, in particular rs708723^11^, and whether it is the causal variant in this region, we investigated the LD between the two variants. The *RAB29* p.Arg175Lys and the GWAS variant showed an r^2^=0.0001 and a D’=1. Of the 16 *RAB29* p.Arg175Lys variant carriers, 6 patients also carried the GWAS variant, indicating that there is no correlation in genotype distribution in GP2 and no recombination between alleles.

In addition, regression analyses were performed. When assessing possible additive and interaction effects between the variants, the variants showed no joint interaction (p>0.86), indicating independent effects for this variant on PD risk.

### Shared disease haplotype in *RAB29* p.Arg175Lys variant carriers

We identified a shared haplotype among all (16/16) GP2 variant carriers. The core shared region spanned approximately 230kb, suggesting a potential founder effect (Supplementary Figure S1).

### Reduced penetrance in families with the *RAB29* p.Arg175Lys variant

To assess co-segregation of the *RAB29* p.Arg175Lys variant with disease status, additional family members of variant carriers were recruited for genetic analyses, and pedigrees were constructed from self-reported family histories. The following sample IDs are randomly assigned sequential identifiers and were not derived from any personal or identifying information. Three index individuals (USA1, USA2, LUX1) within GP2 reported a positive family history of PD. The father of the index patient (GP2-ID-12) of the USA1 family had PD, while no neurological disorders were reported for the mother or the grandparents (Figure 2a). In the USA2 family, the *RAB29* p.Arg175Lys variant is present in the brother (GP2-ID-08) of the index patient (GP2-ID-07), who was unaffected by PD at last examination (Figure 2b). He had subtle features of PD on exam, but two consecutive DatScans were normal. The mother of the LUX1 family index patient (GP2-ID-05) was diagnosed with PD and died 15 years after diagnosis (Figure 2c). No sampling was available before her death. GP2-ID-05 showed an overall severe motor impairment with motor fluctuations at 4 years after disease onset, with OFF freezing of gait at this stage. The MDS-UPDRS III score was 64 in ON at LEDD 600 mg/day; the modified Hoehn and Yahr scale score was 2.5; and he had a MoCA score of 23/30. In addition, he showed clinical signs of REM Sleep Behavior Disorder (RBD), which was not polysomnography-proven, and had hyposmia (Sniffin’ Stick test 8/16). He additionally carried a *GBA1* p.Thr408Met variant.

**Figure 2.**
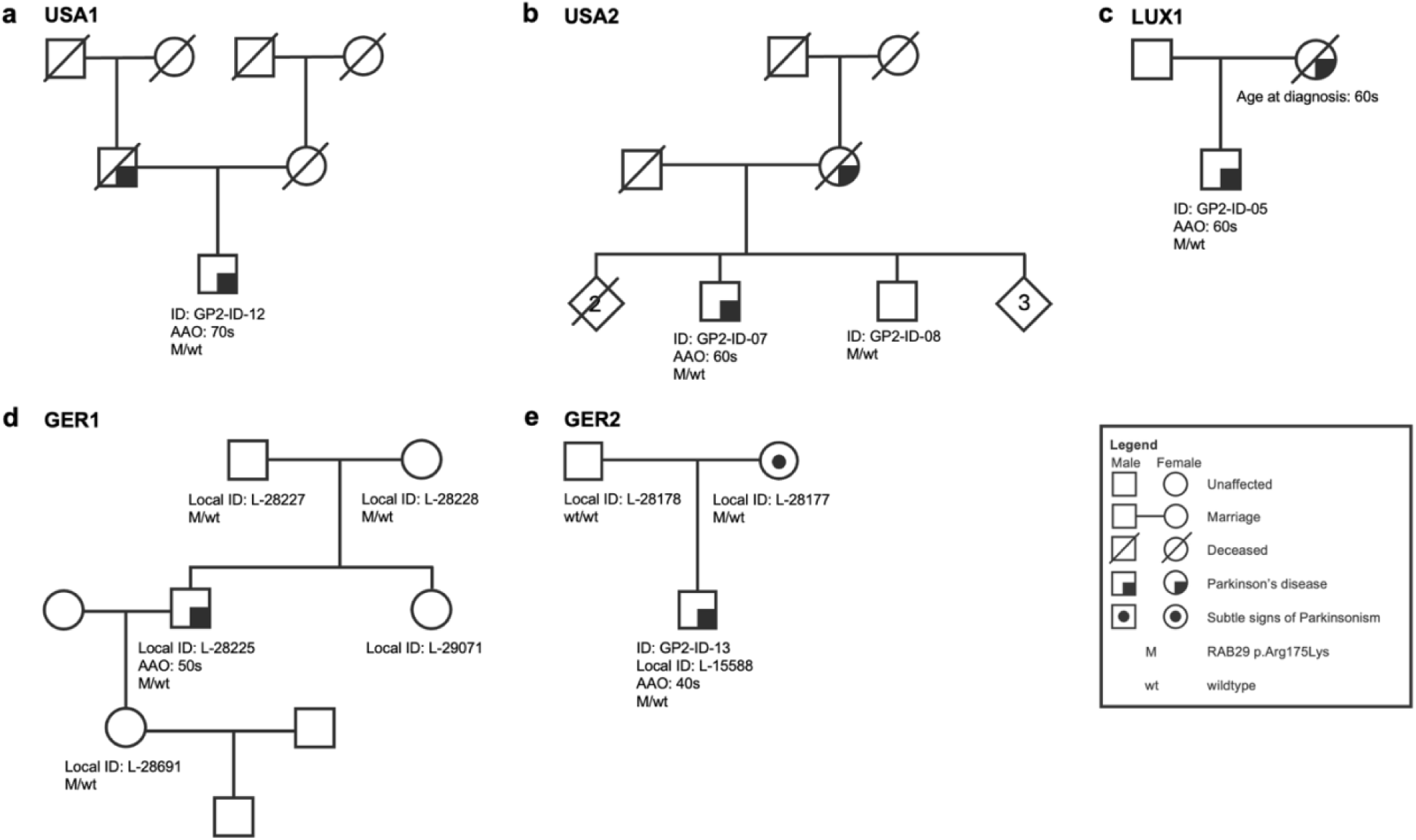
Familial cases and extended families carrying the *RAB29* p.Arg175Lys variant. (a-c) Multi-incident families with PD with a carrier of the *RAB29* p.Arg175Lys variant. (d-e) Assessment of additional family members of *RAB29* p.Arg175Lys variant carriers shows reduced penetrance in these families.

However, segregation analyses could not be performed in these families because DNA samples from the deceased parents were unavailable, and none of the index individuals had children.

Segregation analyses were successfully performed in two additional families (GER1 and GER2), from whom additional biomaterial was collected. In the GER1 family, both the father (L-28227) and the daughter (L-28691) of the index case (L-28225) carried the *RAB29* p.Arg175Lys variant (Figure 2d). Although the father was unavailable for clinical examination, the daughter was clinically unaffected. Neither the unaffected mother (L-28228) nor the unaffected sister (L-29071) carried the variant.

In the GER2 family, the mother (L-28177) of the index case (GP2-ID-13, L-15588) was found to carry the *RAB29* p.Arg175Lys variant (Figure 2e). Clinical assessment revealed subtle signs of parkinsonism; however, she did not fulfill the diagnostic criteria for PD at the time of examination. The unaffected father (L-28178) did not carry the variant.

### Nominal association for *RAB29* in rare variant burden analysis

No significant association was identified using SKAT-O for rare variants in *RAB29, RAB32,* or *RAB38* after correction for multiple testing across ancestry groups and variant categories (Supplementary Table S10). For *RAB29*, the lowest p-value was observed for potentially functional variants in the European ancestry cohort (p=0.0087, FDR=0.143). A nominal association was also observed for loss-of-function variants in European participants (p=0.0462, FDR=0.440).

### RAB29 p.Arg175Lys morphology and LRRK2 kinase activation

#### Immunoblotting reveals no changes in RAB10, RAB12, or LRRK2 phosphorylation in RAB29 p.Arg175Lys

The effect of the RAB29 p.Arg175Lys variant on LRRK2 activity in transiently transfected HEK293 cells was investigated by immunoblotting for RAB10-pThr73, RAB12-pSer106, LRRK2-pSer935, and LRRK2-pSer1292 from whole cell lysates. No significant difference in the phosphorylation of any of the substrates was observed for RAB29 p.Arg175Lys relative to the RAB29 wildtype. In comparison, RAB32.pSer71Arg increased pRAB10, pRAB12, and LRRK2-p1292 phosphorylation 1.8-, 1.5- and 1.4-fold relative to the RAB32 wildtype.

#### Unaltered localization and stability of RAB29 p.Arg175Lys

To examine whether the p.Arg175Lys variant affects the subcellular localization of RAB29, we performed immunofluorescence staining followed by confocal microscopy. RAB29 p.Arg175Lys exhibited a pattern of localization comparable to that of control fibroblasts, with no apparent alteration in its perinuclear localization (Supplementary Figure S2, a-b). We examined total RAB29 protein abundance by Western blotting to determine whether the p.Arg175Lys mutation affects protein stability or expression. Compared with control fibroblasts, cells expressing RAB29 p.Arg175Lys showed no significant difference in total RAB29 protein levels (Supplementary Figure S2, c-d). Together, these findings suggest that the p.Arg175Lys mutation does not significantly affect RAB29 protein localization or protein level.

#### Modestly increased LRRK2 substrate phosphorylation in RAB29 p.Arg175Lys fibroblasts

We assessed the phosphorylation status of RAB10-Thr73, a direct substrate of LRRK2, as well as LRRK2-Ser935, a well-studied biomarker site of LRRK2 conformation. LRRK2-Ser935 is dephosphorylated when LRRK2 adopts an active conformation, as occurs with pathogenic LRRK2 mutations or following treatment with Type-I kinase inhibitors^17^. As a control, cells were treated with ±MLi-2, a specific LRRK2 Type-I inhibitor, to confirm that the phosphorylation of pT73-RAB10 is LRRK2-dependent. Compared to control cells, RAB29 p.Arg175Lys resulted in a modest increase in LRRK2-mediated RAB10 pT73 phosphorylation (Figure 3, a-b). RAB29 p.Arg175Lys did not induce dephosphorylation of LRRK2-Ser935, suggesting that the variant may produce only a modest enhancement of LRRK2 activity without inducing major conformational changes in LRRK2 (Figure 3, a-b).

**Figure 3.**
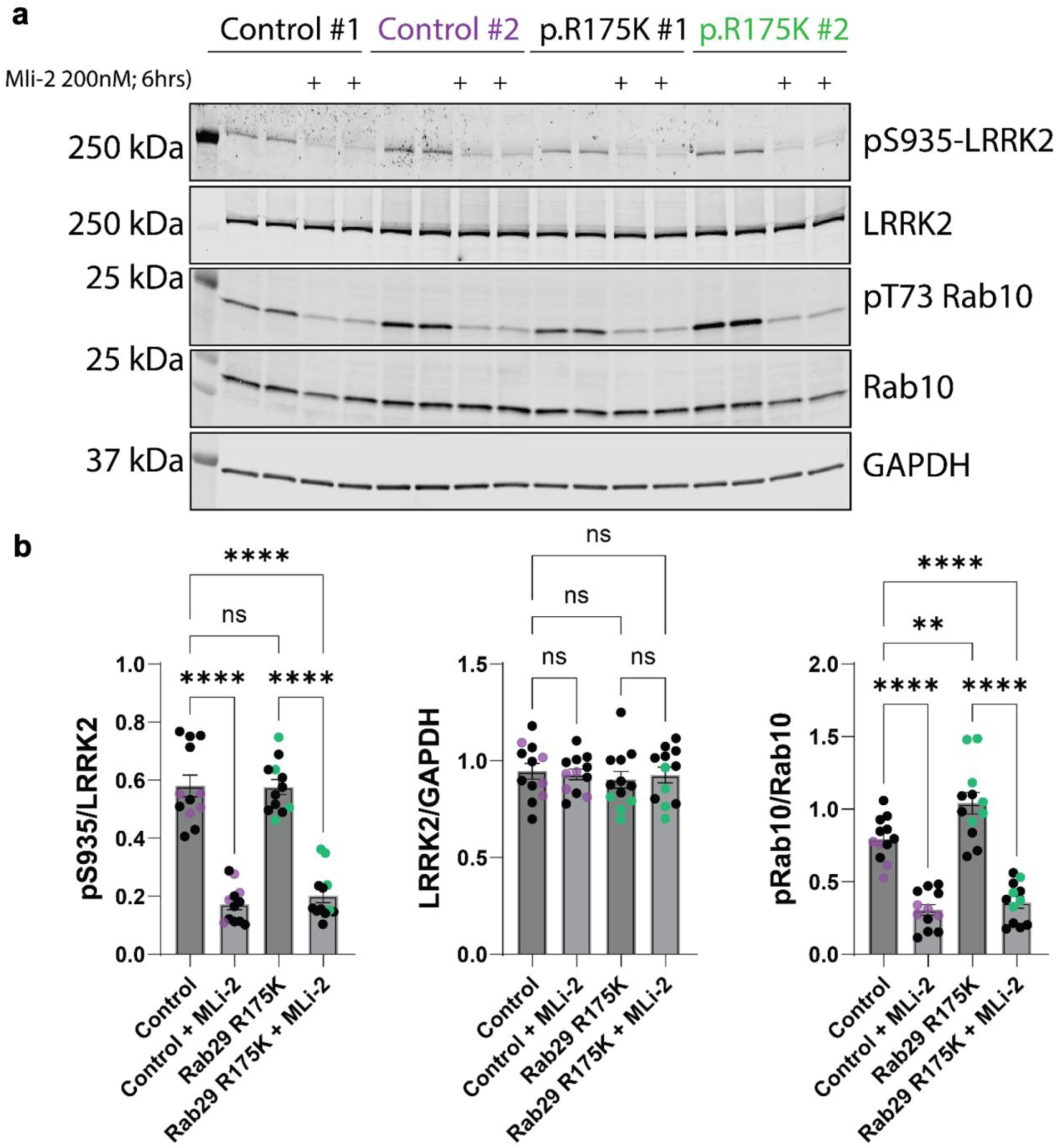
RAB10 phosphorylation in fibroblasts from *RAB29* p.Arg175Lys variant carriers and non-carriers. (a) Representative western blot data of pS935-LRRK2, LRRK2, pT73-RAB10/RAB10 and GAPDH in non-carrier and *RAB29* p.Arg175Lys variant carriers fibroblast cell lines. (b) Quantification of protein lysates analyzed in (a). Data presented as mean ±S.E.M. Statistical analysis was determined through a two-way ANOVA with a Tukey multiple comparisons post-hoc test, where significant findings are reported relative to control. *p<0.05, **p<0.01, ***p<0.001, ****p<0.0001.

#### Altered lysosomal morphology and proteolytic activity in RAB29 p.Arg175Lys fibroblasts

RAB29^18,19^ and LRRK2^20,21^ are closely linked regulators of lysosomal homeostasis, with the RAB29-LRRK2 pathway influencing lysosomal size, morphology, and functional capacity. To determine whether the RAB29 p.Arg175Lys mutation affects lysosomal function through an LRRK2-dependent pathway, we assessed lysosomal morphology and proteolytic activity. Immunofluorescence and confocal microscopy of LAMP1, a membrane glycoprotein of lysosomes, revealed a modest increase in total LAMP1 area in RAB29 p.Arg175Lys cells when compared to that of control cells, which was partially rescued by MLi-2 treatment (Figure 4, a-b). This change occurred independent of differences in LAMP1 fluorescence intensity, suggesting that the RAB29 p.Arg175Lys mutation does not influence total LAMP1 levels (Figure 4, a-b). Given this result, we assessed intracellular proteolytic kinetics using DQ-BSA, a fluorogenic protease substrate that generates a strong fluorescent product upon lysosomal proteolysis. Compared with control cells, RAB29 p.Arg175Lys cells showed significantly reduced DQ-BSA fluorescence and fewer DQ-BSA positive puncta (Figure 4, c-d). MLi-2 treatment partially rescued this phenotype, suggesting that the lysosomal defect caused by the RAB29 p.Arg175Lys is mediated in part by LRRK2-dependent mechanisms (Figure 4, c-d). Together, these results suggest that the RAB29 p.Arg175Lys mutation maintains normal cellular localization and protein levels but modestly enhances LRRK2-mediated RAB10 phosphorylation and disrupts lysosomal morphology and proteolysis function.

**Figure 4.**
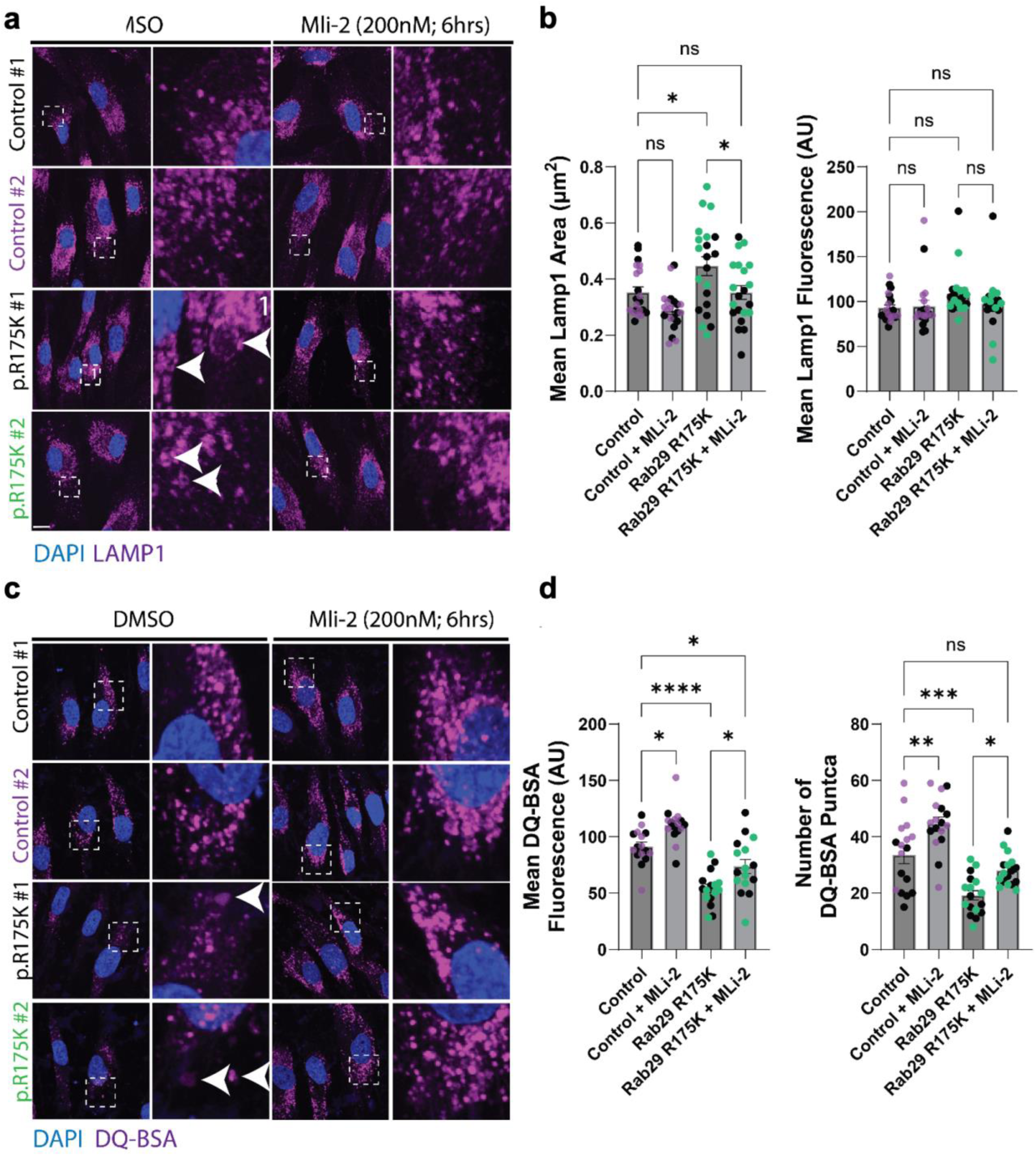
Lysosomal morphology and proteolytic activity in fibroblasts from *RAB29* p.Arg175Lys variant carriers and non-carriers. (a) Representative western blot data of pS935-LRRK2, LRRK2, pT73-RAB10/RAB10 and GAPDH in non-carrier and *RAB29* p.Arg175Lys variant carriers fibroblast cell lines. (b) Quantification of protein lysates analyzed in (a). Data presented as mean ±S.E.M. Statistical analysis was determined through a two-way ANOVA with a Tukey multiple comparisons post-hoc test, where significant findings are reported relative to control. *p<0.05, **p<0.01, ***p<0.001, ****p<0.0001.

## Discussion

In this study, we performed a comprehensive genetic analysis of the closely related RAB GTPase genes *RAB29*, *RAB32*, and *RAB38* in a large international PD study group. By extending our analyses to more than 950,000 individuals from multiple independent groups, we identified an enrichment of the *RAB29* p.Arg175Lys variant among patients with PD (Pooled Firth regression: OR=2.46, p=0.0243; Random-effects meta-analysis: OR=3.53, p=0.0247).

The biological relevance of RAB29 in the LRRK2 pathway has been known for over a decade, with PD-associated defects in RAB29 leading to endolysosomal and Golgi apparatus-related deficits in various animal models^22–24^, indicating that RAB29 is a critical mediator of LRRK2-associated neurodegeneration. RAB29 recruits LRRK2 to the trans-Golgi network and stimulates its kinase activity and downstream phosphorylation of RAB substrates^12^. As R175 lies distal to the defined LRRK2-binding interface, the mechanism by which this substitution enhances RAB29-mediated recruitment or activation of LRRK2 remains unclear.

Fibroblasts derived from *RAB29* p.Arg175Lys variant carriers displayed a modest increase in RAB10 phosphorylation in comparison to non-carriers, indicating an increase in the LRRK2 kinase activity^12,25^. Notably, this phenotype was abolished following treatment with LRRK2 kinase inhibitors, providing mechanistic evidence that the variant acts through the LRRK2 pathway and contributes to PD pathogenesis. In addition, *RAB29* p.Arg175Lys fibroblasts exhibited enlarged lysosomes, indicative of lysosomal stress. Our findings suggest that RAB29 p.Arg175Lys impairs Golgi-to-lysosome trafficking and induces lysosomal stress. Whether lysosomal dysfunction represents a direct consequence of altered RAB29 function or occurs secondary to enhanced LRRK2 signaling remains to be determined.

Due to the rarity of the variant, the number of carriers available for segregation and mechanistic studies did not permit estimation of penetrance. Incomplete penetrance could be relevant to *RAB29*-associated PD, which is also common in other forms of PD, including *RAB32*-, *LRRK2*-, and *GBA1*-associated PD^26–29^. The *GBA1* gene provides a well-established example of risk variants for PD without a definite cause^30,31^. However, *GBA1* variants are more common than the *RAB29* p.Arg175Lys variant. Our findings suggest that *RAB29* p.Arg175Lys may represent another example of a rare variant associated with increased PD susceptibility.

## Conclusion

Our study identifies *RAB29* p.Arg175Lys as a candidate PD risk variant, supported by genetic enrichment and preliminary functional evidence suggesting LRRK2-associated signaling and lysosomal homeostasis. These findings expand our understanding of vesicular and endolysosomal dysfunction in PD.

## Declarations

### Availability of data and materials

Data used in the preparation of this article were obtained from the Global Parkinson’s Genetics Program (GP2; https://gp2.org). Specifically, we used Tier 2 data from GP2 release 11 (https://doi.org/10.5281/zenodo.17753486) and 12 (https://doi.org/10.5281/zenodo.20932193). GP2 data can be requested through AMP PD (https://amp-pd.org).

Data from independent study groups will be available upon request.

### Code Availability

All code generated for this article, and the identifiers for all software programs and packages used, are available on GitHub https://github.com/GP2code/GP2-RAB29 and were given a persistent identifier via Zenodo 10.5281/zenodo.24325351.

### Funding

This research was supported by the Deutsche Forschungsgemeinschaft (DFG, German Research Foundation) and a Heisenberg Grant (TR 1714/8−1) to J.T.

## Data Availability

Data used in the preparation of this article were obtained from the Global Parkinson's Genetics Program (GP2; https://gp2.org). Specifically, we used Tier 2 data from GP2 release 11 (https://doi.org/10.5281/zenodo.17753486) and 12 (https://doi.org/10.5281/zenodo.20932193). GP2 data can be requested through AMP PD (https://amp-pd.org).
Data from independent study groups will be available upon request.
All code generated for this article, and the identifiers for all software programs and packages used, are available on GitHub https://github.com/GP2code/GP2-RAB29 and were given a persistent identifier via Zenodo 10.5281/zenodo.24325351.

## Acknowledgements

This project was supported as part of the Global Parkinson’s Genetics Program (GP2) (https://gp2.org), a research program of Aligning Science Across Parkinson’s (ASAP) (https://ror.org/03zj4c476). ASAP is managed by the Coalition for Aligning Science (CAS) (https://ror.org/00rf4ez40). The Michael J. Fox Foundation for Parkinson’s Research (MJFF) (https://ror.org/03arq3225) is the funding and strategic partner. For a complete list of GP2 members see https://doi.org/10.5281/zenodo.7904831.

Data used in the preparation of this article were obtained from the Parkinson’s Foundation PD GENEration study. PD GENEration is a flagship initiative of the Parkinson’s Foundation in partnership with Aligning Science Across Parkinson’s (ASAP) and the Global Parkinson’s Genetics Program (GP2). Additional financial and in-kind support comes from the Parkinson’s community – industry partners, nonprofit organizations, and individuals whose lives have been touched by Parkinson’s. For up-to-date information on the study, visit https://www.parkinson.org/advancing-research/our-research/pdgeneration. The authors would like to thank the Clinica Neurologica-Rete Metropolitana (Neuromet), led by Giovanna Calandra-Buonaura, and her collaborators Giulia Giannini, Luisa Sambati, and Pietro Guaraldi, for their contribution to patient recruitment at the IRCCS Istituto delle Scienze Neurologiche di Bologna.

Some of the biospecimens used in the analyses presented in this manuscript were obtained from the Northwestern University Movement Disorders Center (MDC) Biorepository. As such, the investigators within MDC Biorepository contributed to the design and implementation of the MDC Biorepository and/or provided data and collected biospecimens, but may not have participated in the analysis or writing of this letter. MDC Biorepository investigators include Rizwan Akhtar, MD, PhD; Tanya Simuni, MD; Dimitri Krainc, MD, PhD; Puneet Opal, MD, PhD; Joanna Blackburn, MD; and Monika Szela, MHA. A gift from the Malkin family generously supported the work of the MDC Biorepository.

The authors thank Hussan Maroof (University of Florida) for their efforts toward the functional studies.

## Notes

### Competing Interest Statement

The authors have declared no competing interest.

