## Supplementary Text, Tables, and Figures for "*RAB29* p.Arg175Lys in Parkinson’s disease"

### Supplementary Text, Supplementary Tables and Figures

### Detailed Methods as Supplementary Text

#### Discovery dataset – Whole-genome sequencing data from the Global Parkinson’s Genetics Program

Whole-genome sequencing (WGS) data were obtained from release 12 (R12) of the Global Parkinson’s Genetics Program (GP2). Within each GP2 study group, PD was diagnosed by the site-specific movement disorders specialist based on clinical criteria for PD. For the data analysis, phenotypes provided in the GP2 clinical manifest were classified based on reported diagnoses and derived phenotypes. Derived from the GP2 clinical manifest, individuals were assigned as individuals with PD if the clinical phenotype was indicated as “PD” or “Affected_PD”, provided that their reported diagnosis was not “SWEDD” (scans without evidence of dopaminergic deficit) or “tremor”. Individuals were classified as healthy controls if their phenotype was indicated as “Control”. All remaining individuals were classified as “Others”.

The discovery dataset comprised 37,104 individuals with PD (22,871 male and 14,217 female), 15,825 healthy controls without neurodegenerative disorders (7,287 male and 8,532 female), and 10,343 individuals with other neurodegenerative disorders, movement disorders, or unaffected PD family members (5,387 male and 4,929 female), representing eleven distinct genetic ancestries (Supplementary Table S1). Within the GP2 data analysis workflow, genetic ancestry was determined using GenoTools (v.1.3.5 and later), a Python package specifically developed to streamline population genetics research by integrating ancestry estimation, quality control, and GWAS capabilities, enabling custom ancestry model training and serialization[1].

Quality control was performed separately for each ancestry-specific dataset using PLINK 1.9 and 2.0[2]. Variants with missing call rates >5% were excluded prior to downstream analyses. Genomic regions corresponding to *RAB32* (GRCh38: chr6:146543833-146554953), *RAB29* (GRCh38: chr1:205767986-205775482), and *RAB38* (GRCh38: chr11: 88113251-88175443) were extracted using PLINK and subsequently annotated using a custom ANNOVAR pipeline[3]. Rare non-synonymous variants with a minor allele frequency (MAF) <0.0001 in gnomAD were retained for further investigation across ancestries.

### Genotype array data from the Global Parkinson’s Genetics Program and imputed *RAB29* p.Arg175Lys variant

Imputed array genotype data from R12 within GP2 were investigated for the *RAB29* p.Arg175Lys variant. Within GP2, all genotype data were imputed using the TOPMed reference panel[4], separated by chromosomes, filtered for a standard imputation quality >0.3, and separated by genetically defined ancestry groups before imputation. The array genotype group comprised 64,227 individuals with PD (39,635 male and 24,592 female), 33,424 healthy controls without neurodegenerative disorders (16,162 male and 17,262 female), and 27,291 individuals with other neurodegenerative or movement disorders (13,380 male and 13,911 female) representing eleven distinct genetic ancestries (Supplementary Table S2). Of these individuals, 24,348 with PD, 13,958 healthy controls, and 8,697 individuals with other neurological disorders have both WGS and genotyping data available. Carriers of the *RAB29* p.Arg175Lys variant were extracted using PLINK[2].

### Meta-analysis across groups

Additional independent study groups were screened for the *RAB29* p.Arg175Lys variant to identify additional variant carriers, including the datasets from GP2 R12, the UK Biobank, McGill University, the University of Tübingen, Centogene, Genentech, the Institute for Clinical Research on Cancers and Blood (IRCCS) Mondino Foundation of Pavia, the IRCCS Istituto delle Scienze Neurologiche di Bologna, and the University of Lübeck. In total, 950,041 individuals were assessed for the presence of this variant.

Study-group-specific association tests, pooled analyses, and sensitivity meta-analyses were performed to evaluate the association between *RAB29* p.Arg175Lys variant carrier status and PD risk across independent groups. All analyses were restricted to individuals of European ancestry, and potential duplicate individuals across datasets were excluded. Related individuals, proxy individuals, and individuals with PD-related diagnoses, e.g., Multiple System Atrophy (MSA), Lewy Body Dementia (LBD), and Progressive Supranuclear Palsy (PSP), were excluded.

For the individual group analysis, the association between variant carrier status and PD was assessed in each study group using Fisher’s exact test applied to a 2x2 contingency table. Odds ratios (ORs), exact 95% confidence intervals (CIs), and two-sided p-values were calculated. Study groups with no variant carriers among patients with PD and non-PD individuals were considered uninformative for estimating the association.

In an unadjusted pooled analysis, carrier counts and sample sizes were combined across all eligible groups to obtain a pooled estimate of the association between *RAB29* p.Arg175Lys and PD. The pooled OR, exact 95% CI, and two-sided p-values were calculated using Fisher’s exact test. This analysis did not account for study site or individual-level covariates.

To assess the robustness of the association across broader recruitment settings, study groups were additionally aggregated into three predefined groups: GP2, biobanks (UK Biobank, Tübingen, Centogene, and Genentech), and additional clinical cohorts (McGill, IRCCS Pavia, IRCCS Bologna, and Lübeck). Carrier counts and sample sizes were summed within each group. A common-effect meta-analysis was performed using the Mantel-Haenszel method, and a separate random-effects meta-analysis was conducted using restricted maximum likelihood (REML) to estimate between-group variance, implemented in the R package (v.4.5.2) *meta*[5]. Group-specific ORs and their confidence intervals were derived from the aggregated 2x2 contingency table. Between-study heterogeneity was quantified using the $I^2$ statistic and the between-group variance estimate ($\tau^2$). A continuity correction of 0.5 was applied for zero cell frequencies in the meta-analysis.

### *RAB29* p.Arg175Lys and known *RAB29* GWAS loci

Multiple GWAS have previously found *RAB29* to be associated with PD risk[6-10]. To assess the relationship between the *RAB29* p.Arg175Lys variant and established GWAS risk variants within the *RAB29* locus, particularly rs708723[10], we investigated linkage disequilibrium (LD) using PLINK. In addition, multiple logistic regression analyses were performed. Disease status (PD versus control) was used as the dependent variable. At the same time, genetic variants were included either individually, as additive or interaction terms, or jointly within the same model as covariates. Regression coefficients ($\beta$), standard errors (SE), and corresponding p-values were reported.

### Disease haplotype analysis in *RAB29* p.Arg175Lys variant carriers

We determined whether carriers of the *RAB29* p.Arg175Lys variant shared a common ancestral genetic background by performing haplotype analyses in both the GP2 WGS discovery study group and the GP2 genotyping group. Genomic regions extending 1 Mb upstream and downstream of the variant of interest were extracted using PLINK[2]. Variants were normalized against the GRCh38 reference genome (Genome Reference Consortium), and phasing was performed using BEAGLE 5.2[11]. Common variants with a MAF>0.3 were retained for haplotype construction, and the variant of interest was subsequently added to the phased dataset. For visualization, only the phased haplotype carrying the variant of interest was plotted for each variant carrier.

### Assessment of families with *RAB29* p.Arg175Lys variant

Variant carriers reporting a positive or uncertain family history of PD were investigated in greater detail to assess potential segregation of identified variants with disease status. Clinical data and available biomaterial were requested from the original submitters and contributing centers. When feasible, affected families carrying variants of interest were re-contacted by trained movement disorder specialists. Additional family members were recruited for segregation analyses, and available DNA samples were subjected to targeted genetic testing to determine variant status in affected and unaffected relatives. In addition, blood, plasma, and fibroblast samples were collected whenever possible.

Pedigrees were constructed based on the patient’s self-reported family history. Sanger sequencing was performed in all individuals with available DNA samples (Primer Sequences: forward: 5’-GGCAACCAAAGGGAAGAGACT-3’, reverse: 5’-ATAACTGGGGACAAAGGGGC-3’), as previously described[12].

### Rare variant burden analysis in *RAB29*, *RAB32*, and *RAB38*

Rare-variant burden analyses were performed using WGS data from GP2 R12. Statistical power was estimated for each ancestry using PAGEANT under Scenario 3, which assumes a MAF-dependent effect-size model in which rarer variants have larger effects[13]. Only the top three ancestry groups with ≥50% estimated power were retained: African (AFR; 71%), East Asian (EAS; 50.4%), and European (EUR; 96%). These analyses included 38,200 participants in total: 28,183 patients with

PD and 10,017 neurologically healthy controls (Supplementary Table S3). Age at onset (AAO) was used for patients with PD when available, while age at sample collection was used for controls. Quality control was performed using the harmonized GP2 WGS pipeline within the Verily Workbench. Analyses were restricted to unrelated individuals, and variants were annotated using ANNOVAR[3] based on the GRCh38 genome assembly.

Samples from study groups that included PD-enriched recruitment were excluded, and analyses were restricted to unrelated individuals. Second-degree or closer relatives were identified using a kinship coefficient >0.0884 and pruned while preferentially retaining affected individuals. Covariates included sex, age, and the first five ancestry-specific principal components.

Rare variants were grouped into potentially functional, coding, predicted loss-of-function, and highly deleterious categories, with the latter defined by a CADD Phred score >20. Gene-based association testing was performed using SKAT-O implemented in RVTests, adjusting for sex, age, and the first five ancestry-specific principal components. Multiple testing was controlled using the Benjamini–Hochberg false discovery rate (FDR).

### Mechanistic studies

#### *Cell Culture, Transfection, and Lysis*

HEK293 *LRRK2* KO cells were grown at 37 °C in Dulbecco’s modified Eagle medium supplemented with fetal calf serum (10% v/v), *L*-glutamine (2 mM), penicillin (100 U/mL), and streptomycin (100 µg/mL). Cells were transfected in accordance with previously established protocols (https://dx.doi.org/10.17504/protocols.io.bw4bpgsn). Briefly, the cells were cultured in 6 cm plates until they reached 60−70% confluency. LRRK2 and Rab plasmids (1.6 µg LRRK2: 0.4 µg Rab) were incubated with PEI (3:1 PEI:DNA, pH 7.4, 15 min) in OPTI-MEM (100 µL per well) and introduced to the culture. After 24 h, the media was aspirated, and lysis buffer (50mM Tris-HCl, pH 7.4, 10 mM Sodium β-glycerophosphate, 10 mM Sodium pyrophosphate, 150 mM NaCl, 10% w/v glycerol, complete EDTA-free protease inhibitor cocktail, PhosStop, 1% v/v Triton) was added. After scraping the lysates, they were centrifuged (17,000 × *g*, 10 min), and the protein content in the supernatant was determined by Bradford assay. Lysates were stored at −20 °C.

#### *Immunoblotting*

Immunoblotting of LRRK2 pathway components was performed using previously described methods (dx.doi.org/10.17504/protocols.io.ewov14znkvr2/v2). Briefly, sample lysates were supplemented with LDS (1x) and BME (1.25% v/v), loaded onto NuPage 4-12% Bis-Tris gels (Invitrogen), and run with MOPS buffer. Once separated, the gel contents were wet-transferred to an Amersham Protran 0.45 µm nitrocellulose membrane (Cytiva) in Tris-HCl (48 mM), glycine (39 mM), and MeOH (20% v/v) buffer. The membrane was cut, washed with TBST (20 mM Tris-HCl pH 7.5, 150 mM NaCl, 0.1% v/v Tween-20) and blocked with milk (5% w/v in TBST) for 1h. The membrane was washed again and incubated overnight with primary antibodies in BSA (5% w/v in TBST) at 4 °C. The treated membranes were washed and incubated with secondary antibodies (1:20,000) in milk (5% w/v in TBST) for 1 h, then washed and imaged at 700 and 800 nm.

#### *Establishment of skin biopsy cultures and cell culture*

Fibroblasts from two *RAB29* p.Arg175Lys variant carriers (L-15588 and L-28225) and two unaffected family members who did not carry the variant (L-28178 and L-28228) were used to investigate the levels of phosphorylated RAB10. For this, fibroblasts were grown in DMEM (Cat #11965118; Thermo Fisher Scientific) supplemented with 10% FBS (S1620; BioWest), 2 mM Glutamax (Gibco: 35050061), and 1% penicillin and streptomycin (15140122; Thermo Fisher Scientific). Fibroblast cultures were maintained in T75 culture flasks and split using 0.25% Trypsin at 1:4 throughout experimentation.

#### *Immunofluorescence, antibodies, DQ red BSA assay, and confocal microscopy*

Fibroblasts were seeded on GelTrex (Gibco) coated 12 mm glass coverslips 48 hours prior to experiments. Cells were washed twice in PBS at RT, then fixed in 4% PFA/PBS for 15 min at RT. Fixed cells were washed in 1 x PBS (3 x 5 mins), permeabilized with 0.1% TritonX100/PBS (v/v) at RT for 12 mins, blocked for 45 minutes with 5% NGS/PBS (v/v) and then incubated overnight at 4°C with primary antibodies against RAB29 (Abcam [MJF-R30-124]; ab256526; 1:200) and Lamp1 (Developmental Studies Hybridoma Bank; clone H4A3; 1:250) diluted in 2% NGS/PBS/0.02% Tween-20 under constant agitation. After 16 hours, the cells were washed (3 x 5 min) with 5%

NGS/PBS (v/v) before incubation at RT with Alexa Fluor secondary antibodies and DAPI (1:5000) for 90 minutes. Cells were washed (4 x 5 min) at RT in 1 x PBS before mounting in Fluoromount-GTM (00-4958-02, Invitrogen). In brief, fibroblast cells grown on coverslips were incubated in reduced serum culture medium (1% FBS) and 10 µg/mL of DQ Red BSA (Thermo Fisher Scientific, D12051) at 37 °C for 18 hours. Cells were washed with PBS three times, fixed in 4% PFA/PBA, counterstained with DAPI, and sealed in Fluoromount-GTM (00-4958-02, Invitrogen). DQ-BSA coverslips were imaged within 24 hours of staining to limit dye leaching. Images were acquired using a 60x oil objective on an Olympus Fluoview FV-1000 confocal laser scanning microscope (0.5 µm step size) and then stacked using FIJI ImageJ software (NIH, USA).

#### *Protein extraction and Western blot analysis*

Fibroblasts were washed twice in PBS before lysis in ice-cold 1x Cell Signaling Lysis Buffer (Cell Signaling Technology© #9803S) supplemented with Halt phosphatase inhibitor cocktail (Thermo Fisher Scientific©), and protease inhibitor cocktail (Roche©) and left on ice for 30 min to lyse. Lysates were clarified at 20,000 g for 10 min at 4 °C, and the pelleted debris was removed. Samples were supplemented with NuPage LDS sample buffer 4x (NP0008), boiled for 5 min at 90°C, and analyzed by standard western blot protocols. Antibodies used for WB include LRRK2 (Abcam [MJFF2 c41-2; ab133474, 1:2000), pS935-LRRK2 (Abcam, ab133450; 1:1000), (pT73-RAB10 (Abcam [MJF-R21]; ab230261; 1:1000), RAB10 (Abcam [MJF-R23]; ab237703; 1:3000) and GAPDH (Thermo Fisher Scientific; MA5-15738; 1:10,000).

**Supplementary Table S1.** Number of individuals in the discovery dataset from GP2 with available WGS data (release 12).

| Ancestry | AAC | AFR | AJ | AMR | CAH | CAS | EAS | EUR | FIN | MDE | SAS | Total |
|---|---|---|---|---|---|---|---|---|---|---|---|---|
| **Total** | 1,384 | 6,748 | 3,241 | 2,252 | 897 | 2,302 | 7,517 | 33,910 | 69 | 3,203 | 1,749 | 63,272 |
| **Patients with PD** | 491 | 2,669 | 1,976 | 1,653 | 484 | 853 | 4,797 | 21,909 | 48 | 1,276 | 948 | 37,104 |
| **Controls** | 837 | 4,007 | 414 | 341 | 332 | 1,173 | 1,226 | 5,060 | 8 | 1,861 | 566 | 15,825 |
| **Others** | 56 | 72 | 851 | 258 | 81 | 276 | 1,494 | 6,941 | 13 | 66 | 235 | 10,343 |

AAC: African/Afro-Caribbean, AFR: Sub-Saharan African, AJ: Ashkenazi Jewish, AMR: Admixed American (Latin), CAH: Complex Admixed History, CAS: Central Asian, EAS: East Asian, EUR: European (non-Finnish), FIN: Finnish, MDE: Middle Eastern, SAS: South Asian

**Supplementary Table S2.** Number of individuals from GP2 with available genotype array data (release 12).

| **Ancestry** | **AAC** | **AFR** | **AJ** | **AMR** | **CAH** | **CAS** | **EAS** | **EUR** | **FIN** | **MDE** | **SAS** | **Total** |
|---|---|---|---|---|---|---|---|---|---|---|---|---|
| **Total** | 1,526 | 7,801 | 4,756 | 4,111 | 1,387 | 2,986 | 9,792 | 86,819 | 183 | 3,761 | 1,820 | 124,942 |
| **Patients with PD** | 604 | 3,039 | 2,601 | 2,458 | 892 | 1,293 | 5,800 | 44,805 | 137 | 1,436 | 1,162 | 64,227 |
| **Controls** | 824 | 4,625 | 610 | 1,488 | 399 | 1,446 | 2,993 | 18,314 | 20 | 2,212 | 493 | 33,424 |
| **Others** | 98 | 137 | 1,545 | 165 | 96 | 247 | 999 | 23,700 | 26 | 113 | 165 | 27,291 |

AAC: African/Afro-Caribbean, AFR: Sub-Saharan African, AJ: Ashkenazi Jewish, AMR: Admixed American (Latin), CAH: Complex Admixed History, CAS: Central Asian, EAS: East Asian, EUR: European (non-Finnish), FIN: Finnish, MDE: Middle Eastern, SAS: South Asian

**Supplementary Table S3.** Demographic characteristics for burden analysis in R12 and PAGEANT-estimated statistical power for ancestry-specific rare-variant burden analyses.

| Ancestry | Total | Patients with PD | Controls | Mean age | SD age | Male | Female | Power |
|---|---|---|---|---|---|---|---|---|
| AFR | 6,542 | 2,653 | 3,889 | 63.3 | 11 | 3,885 | 2,657 | **71%** |
| AJ | 1,984 | 1,604 | 380 | 68.6 | 10.3 | 1,265 | 719 | 21.4% |
| AMR | 2,114 | 1,616 | 498 | 62.3 | 12.2 | 1,159 | 955 | 25% |
| CAH | 813 | 471 | 342 | 56.4 | 16.9 | 419 | 394 | 14.7% |
| CAS | 1,972 | 831 | 1,141 | 60.5 | 11.2 | 858 | 1,113 | 30.7% |
| EAS | 5,898 | 4,658 | 1,240 | 64.5 | 10.8 | 3,042 | 2,855 | **50.4%** |
| EUR | 25,760 | 20,872 | 4,888 | 64.7 | 11.7 | 15,445 | 10,292 | **96%** |
| MDE | 3,037 | 1,245 | 1,792 | 59.9 | 13.7 | 1,407 | 1,630 | 42.7% |
| SAS | 1,475 | 916 | 559 | 59.0 | 12.9 | 964 | 511 | 25% |

Ancestry groups with ≥50% estimated statistical power were retained for the primary rare-variant burden analyses. Statistical power was estimated using PAGEANT under Scenario 3, which models variant effect sizes as dependent on minor allele frequency, with rarer variants expected to have larger effects. Mean age and standard deviation (SD) are reported in years. Sex counts may not sum to the total sample size because of missing sex information. AFR: Sub-Saharan African, AJ: Ashkenazi Jewish, AMR: Admixed American (Latin), CAH: Complex Admixed History, CAS: Central Asian, EAS: East Asian, EUR: European (non-Finnish), MDE: Middle Eastern, SAS: South Asian, PD: Parkinson’s disease, SD: Standard deviation, SKAT: Sequence Kernel Association Test, PAGEANT: Power Analysis for Genetic Association Networks/Tests.

**Supplementary Table S4.** Rare non-synonymous variants in *RAB29*, *RAB32*, and *RAB38* in the GP2 WGS dataset.

| Gene | Variant | Chr | Position | SNV ID | Ref | Alt | CADD | gnomAD | Number of PD patients | Number of Others | Number of Controls |
|---|---|---|---|---|---|---|---|---|---|---|---|
| *RAB32* | p.Ser71Arg | 6 | 146544084 | rs200251693 | C | G | 19.66 | $6.6x10^{-6}$ | 39/37,104 | 0/10,343 | 0/15,825 |
| *RAB29* | p.Arg175Lys | 1 | 205770430 | rs141453436 | C | T | 13.93 | $6.6x10^{-5}$ | 12/37,104 | 0/10,343 | 1/15,825 |
| *RAB32* | p.Met1? | 6 | 146543873 | rs778941127 | T | G | 19.78 | NA | 5/37,104 | 1/10,343 | 1/15,825 |
| *RAB38* | p.Met143Ile | 11 | 88149729 | . | C | T | 26.7 | NA | 4/37,104 | 0/10,343 | 0/15,825 |
| *RAB38* | p.Val193Met | 11 | 88114047 | rs371255484 | C | T | 22.5 | $3.9x10^{-5}$ | 4/37,104 | 2/10,343 | 0/15,825 |
| *RAB29* | p.Val90Ile | 1 | 205771582 | rs764234743 | C | T | 23 | $2.0x10^{-5}$ | 3/37,104 | 0/10,343 | 0/15,825 |
| *RAB32* | p.Leu216Ser | 6 | 146554574 | rs376656065 | T | C | 11.4 | $3.9x10^{-5}$ | 3/37,104 | 2/10,343 | 0/15,825 |
| *RAB38* | p.His31Arg | 11 | 88175293 | rs759869486 | T | C | 28.4 | NA | 3/37,104 | 0/10,343 | 0/15,825 |
| *RAB38* | p.Asn138Thr | 11 | 88149745 | rs755523753 | T | G | 22.4 | $2.6x10^{-5}$ | 3/37,104 | 0/10,343 | 0/15,825 |
| *RAB38* | p.Asn139Ser | 11 | 88149742 | rs139725413 | T | C | 20.9 | $2.6x10^{-5}$ | 3/37,104 | 0/10,343 | 1/15,825 |
| *RAB29* | p.Gln25Arg | 1 | 205774883 | rs769693522 | T | C | 21.6 | $6.7x10^{-6}$ | 2/37,104 | 0/10,343 | 0/15,825 |
| *RAB29* | p.Ala17Thr | 1 | 205774908 | rs1414012767 | C | T | 21.8 | $6.6x10^{-6}$ | 2/37,104 | 0/10,343 | 0/15,825 |
| *RAB29* | p.Ser108Gly | 1 | 205771528 | . | T | C | 24.1 | NA | 2/37,104 | 0/10,343 | 0/15,825 |
| *RAB29* | p.Pro117Leu | 1 | 205771500 | rs766320142 | G | A | 23.2 | $1.3x10^{-5}$ | 2/37,104 | 0/10,343 | 1/15,825 |
| *RAB29* | p.Ala93Ser | 1 | 205771573 | rs1483398986 | C | A | 17.05 | $2.6x10^{-5}$ | 2/37,104 | 0/10,343 | 1/15,825 |
| *RAB29* | p.Lys157Arg | 1 | 205770763 | rs749007910 | T | C | 25.6 | $3.3x10^{-5}$ | 2/37,104 | 1/10,343 | 1/15,825 |
| *RAB29* | p.Asp180Val | 1 | 205770415 | rs754472557 | T | A | 23.7 | $2.0x10^{-5}$ | 2/37,104 | 1/10,343 | 1/15,825 |
| *RAB32* | p.Met1? | 6 | 146543872 | rs1398186977 | A | C | 15.79 | NA | 2/37,104 | 0/10,343 | 0/15,825 |
| *RAB32* | p.Gly7Val | 6 | 146543891 | . | G | T | 17.8 | NA | 2/37,104 | 0/10,343 | 0/15,825 |
| *RAB32* | p.Lys27Asn | 6 | 146543952 | . | G | T | 26.8 | NA | 2/37,104 | 0/10,343 | 0/15,825 |
| *RAB32* | p.Gly32Arg | 6 | 146543965 | rs140668715 | G | C | 33 | $4.0x10^{-5}$ | 2/37,104 | 0/10,343 | 0/15,825 |
| *RAB32* | p.Asp107Gly | 6 | 146549533 | rs753133123 | A | G | 29.1 | $2.0x10^{-5}$ | 2/37,104 | 1/10,343 | 0/15,825 |
| *RAB32* | p.Glu115Gly | 6 | 146549557 | rs779882086 | A | G | 26.5 | $6.6x10^{-6}$ | 2/37,104 | 0/10,343 | 1/15,825 |
| *RAB32* | p.Ser156Phe | 6 | 146549680 | . | C | T | 23.9 | NA | 2/37,104 | 0/10,343 | 1/15,825 |
| *RAB32* | p.His165Tyr | 6 | 146549706 | rs200721719 | C | T | 20.6 | $2.0x10^{-5}$ | 2/37,104 | 1/10,343 | 0/15,825 |
| *RAB32* | p.Asp205Asn | 6 | 146554540 | rs751404303 | G | A | 21.2 | $3.3x10^{-5}$ | 2/37,104 | 0/10,343 | 0/15,825 |
| *RAB38* | p.Leu51Phe | 11 | 88175234 | rs762474345 | G | A | 31 | $6.6x10^{-6}$ | 2/37,104 | 0/10,343 | 0/15,825 |
| *RAB38* | p.Ala67Ser | 11 | 88175186 | rs777613432 | C | A | 28.5 | $2.0x10^{-5}$ | 2/37,104 | 0/10,343 | 1/15,825 |
| *RAB38* | p.Arg81Ter | 11 | 88149917 | rs1051717924 | G | A | 40 | $6.6x10^{-6}$ | 2/37,104 | 0/10,343 | 0/15,825 |
| *RAB38* | p.Cys147Tyr | 11 | 88149718 | rs751174045 | C | T | 29.2 | $6.6x10^{-6}$ | 2/37,104 | 0/10,343 | 1/15,825 |
| *RAB38* | p.Val89Asp | 11 | 88149892 | . | A | T | 31 | NA | 2/37,104 | 0/10,343 | 0/15,825 |
| *RAB38* | p.Pro190Leu | 11 | 88114055 | rs761810753 | G | A | 22.7 | $2.0x10^{-5}$ | 2/37,104 | 1/10,343 | 0/15,825 |
| *RAB32* | p.Asn68Asp | 6 | 146544073 | rs1407004789 | A | G | 19.95 | NA | 1/37,104 | 0/10,343 | 0/15,825 |
| *RAB32* | p.Asp70Ala | 6 | 146544080 | . | A | C | 29.4 | NA | 1/37,104 | 0/10,343 | 0/15,825 |
| *RAB32* | p.Leu34Val | 6 | 146543971 | rs753620343 | C | G | 25.3 | $2.6x10^{-5}$ | 1/37,104 | 0/10,343 | 0/15,825 |
| *RAB32* | p.Ala63Asp | 6 | 146544059 | rs775583704 | C | A | 33 | $6.6x10^{-6}$ | 1/37,104 | 1/10,343 | 0/15,825 |
| *RAB32* | p.Thr73Ser | 6 | 146544089 | . | C | G | 26.1 | NA | 1/37,104 | 0/10,343 | 0/15,825 |
| *RAB32* | p.Leu74Met | 6 | 146544091 | . | C | A | 21 | NA | 1/37,104 | 0/10,343 | 0/15,825 |
| *RAB32* | p.Pro9Ser | 6 | 146543896 | . | C | T | 8.36 | NA | 1/37,104 | 0/10,343 | 0/15,825 |
| *RAB32* | p.Leu25Phe | 6 | 146543944 | rs374801392 | C | T | 25.4 | $2.0x10^{-5}$ | 1/37,104 | 0/10,343 | 0/15,825 |
| *RAB32* | p.Arg44Leu | 6 | 146544002 | . | G | T | 34 | NA | 1/37,104 | 0/10,343 | 0/15,825 |
| *RAB32* | p.Ala63Thr | 6 | 146544058 | rs1246186655 | G | A | 29.6 | NA | 1/37,104 | 0/10,343 | 0/15,825 |
| *RAB32* | p.Val66Ile | 6 | 146544067 | rs202112959 | G | A | 25.4 | $2.0x10^{-5}$ | 1/37,104 | 0/10,343 | 0/15,825 |
| *RAB32* | p.Asp8Asn | 6 | 146543893 | rs1159385512 | G | A | 14.29 | $1.3x10^{-5}$ | 1/37,104 | 0/10,343 | 0/15,825 |
| *RAB32* | p.Gly10Val | 6 | 146543900 | rs753823598 | G | T | 13.67 | $6.6x10^{-6}$ | 1/37,104 | 0/10,343 | 0/15,825 |

**Supplementary Table S4.** Rare non-synonymous variants in *RAB29*, *RAB32*, and *RAB38* in the GP2 WGS dataset. (continued)

| Gene | Variant | Chr | Position | SNV ID | Ref | Alt | CADD | gnomAD | Number of PD patients | Number of Others | Number of Controls |
|---|---|---|---|---|---|---|---|---|---|---|---|
| *RAB32* | p.Ala14Thr | 6 | 146543911 | . | G | A | 12.86 | NA | 1/37,104 | 0/10,343 | 0/15,825 |
| *RAB32* | p.Ala15Thr | 6 | 146543914 | . | G | A | 14.94 | NA | 1/37,104 | 0/10,343 | 0/15,825 |
| *RAB32* | p.Ala16Thr | 6 | 146543917 | . | G | A | 13 | NA | 1/37,104 | 1/10,343 | 0/15,825 |
| *RAB32* | p.Ala18Thr | 6 | 146543923 | rs758647031 | G | A | 18.69 | NA | 1/37,104 | 0/10,343 | 0/15,825 |
| *RAB32* | p.Glu23Gln | 6 | 146543938 | . | G | C | 25.3 | NA | 1/37,104 | 0/10,343 | 0/15,825 |
| *RAB32* | p.Leu34Pro | 6 | 146543972 | . | T | C | 26.4 | NA | 1/37,104 | 0/10,343 | 0/15,825 |
| *RAB32* | p.Trp69Gly | 6 | 146544076 | rs757478892 | T | G | 31 | $6.6x10^{-6}$ | 1/37,104 | 0/10,343 | 0/15,825 |
| *RAB32* | p.Lys97Met | 6 | 146549503 | . | A | T | 25 | $6.6x10^{-6}$ | 1/37,104 | 0/10,343 | 0/15,825 |
| *RAB32* | p.Ile108Val | 6 | 146549535 | rs933771682 | A | G | 6.608 | $6.6x10^{-6}$ | 1/37,104 | 0/10,343 | 0/15,825 |
| *RAB32* | p.Lys119Thr | 6 | 146549569 | . | A | C | 25.8 | NA | 1/37,104 | 0/10,343 | 0/15,825 |
| *RAB32* | p.Asp125Gly | 6 | 146549587 | rs1256086794 | A | G | 29.6 | NA | 1/37,104 | 0/10,343 | 0/15,825 |
| *RAB32* | p.Gln153Pro | 6 | 146549671 | rs1222181945 | A | C | 22.1 | NA | 1/37,104 | 0/10,343 | 0/15,825 |
| *RAB32* | p.Glu164Gly | 6 | 146549704 | rs1362231235 | A | G | 27.8 | NA | 1/37,104 | 0/10,343 | 0/15,825 |
| *RAB32* | p.Thr113Ile | 6 | 146549551 | rs755778648 | C | T | 28 | NA | 1/37,104 | 0/10,343 | 0/15,825 |
| *RAB32* | p.His129Tyr | 6 | 146549598 | rs145525064 | C | T | 21.2 | $1.3x10^{-5}$ | 1/37,104 | 0/10,343 | 0/15,825 |
| *RAB32* | p.Pro135Arg | 6 | 146549617 | . | C | G | 24.1 | NA | 1/37,104 | 0/10,343 | 0/15,825 |
| *RAB32* | p.Leu140Phe | 6 | 146549631 | rs775962937 | C | T | 27.1 | NA | 1/37,104 | 1/10,343 | 0/15,825 |
| *RAB32* | p.Gly133Ser | 6 | 146549610 | . | G | A | 27 | NA | 1/37,104 | 0/10,343 | 0/15,825 |
| *RAB32* | p.Gly166Asp | 6 | 146549710 | rs199899656 | G | A | 26.8 | $2.0x10^{-5}$ | 1/37,104 | 0/10,343 | 0/15,825 |
| *RAB32* | p.Trp170Cys | 6 | 146549723 | rs775669098 | G | C | 32 | $2.0x10^{-5}$ | 1/37,104 | 0/10,343 | 0/15,825 |
| *RAB32* | p.Phe114Ser | 6 | 146549554 | . | T | C | 28.8 | NA | 1/37,104 | 0/10,343 | 0/15,825 |
| *RAB32* | p.Gln197Arg | 6 | 146554517 | . | A | G | 16.84 | NA | 1/37,104 | 0/10,343 | 0/15,825 |
| *RAB32* | p.His196Tyr | 6 | 146554513 | . | C | T | 17.12 | NA | 1/37,104 | 0/10,343 | 0/15,825 |
| *RAB32* | p.Ala218Glu | 6 | 146554580 | rs1168402857 | C | A | 15.46 | NA | 1/37,104 | 0/10,343 | 0/15,825 |
| *RAB32* | p.Arg186Gln | 6 | 146554484 | rs191765199 | G | A | 23.6 | $2.6x10^{-5}$ | 1/37,104 | 0/10,343 | 0/15,825 |
| *RAB32* | p.Val189Leu | 6 | 146554492 | rs1158002214 | G | C | 27.6 | NA | 1/37,104 | 0/10,343 | 0/15,825 |
| *RAB32* | p.Val194Ile | 6 | 146554507 | . | G | A | 14.36 | NA | 1/37,104 | 0/10,343 | 0/15,825 |
| *RAB32* | p.Arg217Ile | 6 | 146554577 | rs887364783 | G | T | 4.067 | $6.6x10^{-6}$ | 1/37,104 | 0/10,343 | 0/15,825 |
| *RAB32* | p.Ile209Asn | 6 | 146554553 | rs781139393 | T | A | 26.4 | $1.3x10^{-5}$ | 1/37,104 | 0/10,343 | 0/15,825 |
| *RAB38* | p.Gln32Arg | 11 | 88175290 | rs1399459694 | T | C | 25.3 | $6.6x10^{-6}$ | 1/37,104 | 0/10,343 | 0/15,825 |
| *RAB38* | p.His37Tyr | 11 | 88175276 | rs141415590 | G | A | 25.6 | $7.2x10^{-5}$ | 1/37,104 | 0/10,343 | 0/15,825 |
| *RAB38* | p.Gln62Ter | 11 | 88175201 | . | G | A | 51 | NA | 1/37,104 | 0/10,343 | 0/15,825 |
| *RAB38* | p.Thr23Ile | 11 | 88175317 | . | G | A | 33 | NA | 1/37,104 | 0/10,343 | 0/15,825 |
| *RAB38* | p.Ala3Val | 11 | 88175377 | . | G | A | 16.38 | NA | 1/37,104 | 0/10,343 | 0/15,825 |
| *RAB38* | p.Gly43Cys | 11 | 88175258 | . | C | A | 34 | NA | 1/37,104 | 0/10,343 | 0/15,825 |
| *RAB38* | p.Arg60His | 11 | 88175206 | . | C | T | 31 | NA | 1/37,104 | 0/10,343 | 0/15,825 |
| *RAB38* | p.Trp64Ter | 11 | 88175193 | . | C | T | 48 | 0 | 1/37,104 | 0/10,343 | 0/15,825 |
| *RAB38* | p.Leu63Pro | 11 | 88175197 | rs1040319754 | A | G | 33 | NA | 1/37,104 | 0/10,343 | 0/15,825 |
| *RAB38* | p.Ile66Ser | 11 | 88175188 | . | A | C | 32 | NA | 1/37,104 | 0/10,343 | 0/15,825 |
| *RAB38* | p.Leu9Pro | 11 | 88175359 | . | A | G | 31 | NA | 1/37,104 | 0/10,343 | 0/15,825 |
| *RAB38* | p.Met84Val | 11 | 88149908 | rs140912752 | T | C | 17.21 | $2.6x10^{-5}$ | 1/37,104 | 0/10,343 | 0/15,825 |
| *RAB38* | p.Lys111Arg | 11 | 88149826 | . | T | C | 27.4 | NA | 1/37,104 | 0/10,343 | 0/15,825 |
| *RAB38* | p.Asn138Ser | 11 | 88149745 | rs755523753 | T | C | 21.6 | NA | 1/37,104 | 0/10,343 | 0/15,825 |
| *RAB38* | p.Lys142Glu | 11 | 88149734 | . | T | C | 24.5 | NA | 1/37,104 | 0/10,343 | 0/15,825 |
| *RAB38* | p.Thr76Met | 11 | 88149931 | rs760114172 | G | A | 32 | $6.6x10^{-6}$ | 1/37,104 | 0/10,343 | 0/15,825 |

**Supplementary Table S4.** Rare non-synonymous variants in *RAB29*, *RAB32*, and *RAB38* in the GP2 WGS dataset. (continued)

| Gene | Variant | Chr | Position | SNV ID | Ref | Alt | CADD | gnomAD | Number of PD patients | Number of Others | Number of Controls |
|---|---|---|---|---|---|---|---|---|---|---|---|
| *RAB38* | p.Ala100Gly | 11 | 88149859 | . | G | C | 25.6 | NA | 1/37,104 | 0/10,343 | 0/15,825 |
| *RAB38* | p.Ala100Val | 11 | 88149859 | . | G | A | 30 | $6.6x10^{-6}$ | 1/37,104 | 0/10,343 | 0/15,825 |
| *RAB38* | p.Pro119Leu | 11 | 88149802 | rs762740402 | G | A | 26.3 | $6.6x10^{-6}$ | 1/37,104 | 0/10,343 | 0/15,825 |
| *RAB38* | p.Gln131Glu | 11 | 88149767 | rs777987296 | G | C | 24.3 | $6.6x10^{-6}$ | 1/37,104 | 0/10,343 | 0/15,825 |
| *RAB38* | p.Arg77Lys | 11 | 88149928 | rs1204029909 | C | T | 26.4 | NA | 1/37,104 | 0/10,343 | 0/15,825 |
| *RAB38* | p.Arg81Leu | 11 | 88149916 | . | C | A | 31 | NA | 1/37,104 | 0/10,343 | 0/15,825 |
| *RAB38* | p.Gly85Val | 11 | 88149904 | . | C | A | 28.7 | NA | 1/37,104 | 0/10,343 | 0/15,825 |
| *RAB38* | p.Asp91Asn | 11 | 88149887 | rs781587258 | C | T | 32 | $1.3x10^{-5}$ | 1/37,104 | 0/10,343 | 0/15,825 |
| *RAB38* | p.Leu124Phe | 11 | 88149786 | . | C | G | 21.1 | NA | 1/37,104 | 0/10,343 | 0/15,825 |
| *RAB38* | p.Cys129Tyr | 11 | 88149772 | . | C | T | 29 | NA | 1/37,104 | 0/10,343 | 0/15,825 |
| *RAB38* | p.Asp130Asn | 11 | 88149770 | . | C | T | 29.3 | NA | 1/37,104 | 0/10,343 | 0/15,825 |
| *RAB38* | p.Asp130Tyr | 11 | 88149770 | . | C | A | 29.4 | NA | 1/37,104 | 0/10,343 | 0/15,825 |
| *RAB38* | p.Gly151Asp | 11 | 88149706 | rs929768751 | C | T | 25.2 | NA | 1/37,104 | 0/10,343 | 0/15,825 |
| *RAB38* | p.Phe72Cys | 11 | 88149943 | rs753236129 | A | C | 29.9 | $1.3x10^{-5}$ | 1/37,104 | 0/10,343 | 0/15,825 |
| *RAB38* | p.Tyr80His | 11 | 88149920 | . | A | G | 28.8 | NA | 1/37,104 | 0/10,343 | 0/15,825 |
| *RAB38* | p.Met137Thr | 11 | 88149748 | rs1307692041 | A | G | 15.27 | NA | 1/37,104 | 0/10,343 | 0/15,825 |
| *RAB38* | p.Arg171Gly | 11 | 88114113 | rs772954708 | T | C | 23.1 | NA | 1/37,104 | 0/10,343 | 0/15,825 |
| *RAB38* | p.Lys201Arg | 11 | 88114022 | . | T | C | 11.98 | NA | 1/37,104 | 0/10,343 | 0/15,825 |
| *RAB38* | p.Ser204Gly | 11 | 88114014 | rs748892433 | T | C | 20.5 | NA | 1/37,104 | 0/10,343 | 0/15,825 |
| *RAB38* | p.Ala169Asp | 11 | 88114118 | rs1200867702 | G | T | 32 | $6.6x10^{-6}$ | 1/37,104 | 1/10,343 | 0/15,825 |
| *RAB38* | p.Pro195Ser | 11 | 88114041 | . | G | A | 22.5 | NA | 1/37,104 | 0/10,343 | 0/15,825 |
| *RAB38* | p.Ile164Thr | 11 | 88114133 | rs749611534 | A | G | 22.3 | $2.6x10^{-5}$ | 1/37,104 | 1/10,343 | 0/15,825 |
| *RAB38* | p.Ser170Pr | 11 | 88114116 | . | A | G | 26.9 | NA | 1/37,104 | 0/10,343 | 0/15,825 |

Chr: Chromosome, SNV ID: Single nucleotide variant identifier, Ref: Reference allele, Alt: Alternative allele, CADD: Combined Annotation Dependent Depletion score, gnomAD: allele frequency score in the Genome Aggregation Database

**Supplementary Table S5.** Clinical overview of *RAB29* p.Arg175Lys variant carriers in the GP2 R12 study group.

| GP2ID | Dataset | Ancestry | Diagnosis | Sex | Age at collection | Age at onset | Age at last follow-up | Family history |
|---|---|---|---|---|---|---|---|---|
| GP2-ID-01 | WGS | EUR | PD | Male | 60s | 50s | - | No |
| GP2-ID-02 | WGS | EUR | PD | Female | 60s | 60s | - | No |
| GP2-ID-03 | WGS/NBA | EUR | PD | Female | - | - | - | - |
| GP2-ID-04 | WGS | EUR | PD | Female | 70s | 60s | - | No |
| GP2-ID-05 | WGS/NBA | EUR | PD | Male | 60s | 60s | 70s | Yes |
| GP2-ID-06 | WGS | EUR | PD | Female | 60s | - | - | Yes |
| GP2-ID-07 | WGS/NBA | EUR | PD | Male | 60s | 60s | 60s | Yes |
| GP2-ID-08 | WGS/NBA | EUR | Unaffected | Male | 70s | 70s | 70s | Yes |
| GP2-ID-09 | WGS/NBA | EUR | PD | Male | 50s | 40s | - | - |
| GP2-ID-10 | WGS | EUR | PD | Male | 50s | 40s | - | No |
| GP2-ID-11 | WGS | EUR | PD | Female | 60s | - | - | - |
| GP2-ID-12 | NBA | EUR | PD | Male | 70s | 70s | 70s | Yes |
| GP2-ID-13 | NBA | EUR | PD | Male | 50s | 40s | - | - |
| GP2-ID-14 | NBA | EUR | PD | Female | - | - | - | - |
| GP2-ID-15 | NBA | EUR | PD | Male | - | - | - | - |
| GP2-ID-16 | NBA | EUR | Control | Male | 60s | - | - | No |
| GP2-ID-17 | WGS | EUR | PD | Male | 60s | 50s | - | No |
| GP2-ID-18 | WGS | EUR | Control | Female | 60s | - | - | No |
| GP2-ID-19 | NBA | EUR | PD | Male | 80s | 70s | 80s | Yes |

WGS: Whole-genome sequencing data, NBA: Neuro Booster Array (Genotyping data)

**Supplementary Table S6.** Number of *RAB29* p.Arg175Lys variant carriers across ancestries within GP2 (release 12).

| Ancestry | AAC | AFR | AJ | AMR | CAH | CAS | EAS | EUR | FIN | MDE | SAS | Total |
|---|---|---|---|---|---|---|---|---|---|---|---|---|
| **Total** | 1,751 | 8,011 | 5,798 | 5,562 | 1,570 | 3,213 | 11,119 | 97,412 | 204 | 4,173 | 2,398 | 141,211 |
| ***RAB29* p.Arg175Lys/ Patients with PD** | 0/726 | 0/3,147 | 0/3,513 | 3,593 | 0/1,023 | 0/1,392 | 0/6,482 | 16/53,649 ($3.0 \times 10^{-4}$) | 0/155 | 0/1,826 | 0/1,477 | 16/76,983 ($2.1 \times 10^{-4}$) |
| ***RAB29* p.Arg175Lys/ Controls** | 0/898 | 0/4,710 | 0/717 | 1,633 | 0/427 | 0/1,519 | 0/3,016 | 2/19,464 ($5.1 \times 10^{-5}$) | 0/22 | 0/2,230 | 0/655 | 2/35,291 ($2.8 \times 10^{-5}$) |
| ***RAB29* p.Arg175Lys/ Others** | 0/127 | 0/154 | 0/1,568 | 336 | 0/120 | 0/302 | 0/1,621 | 1/24,299 ($8.2 \times 10^{-5}$) | 0/27 | 0/117 | 0/266 | 1/28,937 ($6.9 \times 10^{-5}$) |

AAC: African/Afro-Caribbean, AFR: Sub-Saharan African, AJ: Ashkenazi Jewish, AMR: Admixed American (Latin), CAH: Complex Admixed History, CAS: Central Asian, EAS: East Asian, EUR: European (non-Finnish), FIN: Finnish, MDE: Middle Eastern, SAS: South Asian

**Supplementary Table S7.** Overview of *RAB29* p.Arg175Lys variant carriers across groups.

| Study group | Patients with PD | Controls | Others | Mixed<br>(Controls and Others) |
|---|---|---|---|---|
| GP2 | 16/76,982 | 2/35,291 | 1/28,938 | - |
| UK Biobank | 0/4,551 | 7/314,043 | 3/151,497 | - |
| Tübingen | 1/454 | - | - | 12/39,344 |
| Centogene | 1/6,290 | 4/36,007 | - | 18/~215,000 |
| Genentech | 2/2,710 | 3/8,562 | - | - |
| McGill | 4/5,823 | 1/5,335 | 1/525 | - |
| IRCCS (Bologna) | 0/573 | 0/718 | 0/4,125 | 1/1,375 |
| IRCCS (Pavia) | 0/248 | 0/804 | - | 4/10,013 |
| Lübeck | 0/569 | 0/264 | - | - |
| **Total** | **24/98,200 ($2.4x10^{-4}$)** | **17/401,024 ($4.2x10^{-5}$)** | **5/185,085 ($2.7x10^{-5}$)** | **35/265,732 ($1.3x10^{-4}$)** |

**Supplementary Table S8.** Individual study group analysis of *RAB29* p.Arg175Lys variant carriers using Fisher’s exact test and pooled Firth penalized logistic regression adjusted for study site.

| Study group | *RAB29* p.Arg175Lys with PD | Patients with PD (total) | Non-PD individuals with *RAB29* p.Arg175Lys | Non-PD individuals (total) | Odds Ratios [95% CI] | P-value |
| --- | --- | --- | --- | --- | --- | --- |
| GP2 (R12) | 16 | 52,375 | 2 | 18,857 | 2.88 [0.68; 25.83] | 0.1843 |
| UK Biobank | 0 | 3,875 | 4 | 269,207 | 0 [0; 105.21] | 1 |
| Tübingen | 1 | 454 | 12 | 39,344 | 7.24 [0.17; 49.09] | 0.1386 |
| Centogene | 1 | 6,290 | 4 | 36,007 | 1.43 [0.03; 14.47] | 0.5529 |
| Genentech | 2 | 2,710 | 3 | 8,562 | 2.11 [0.18; 18.40] | 0.5998 |
| McGill | 4 | 5,823 | 1 | 5,335 | 3.67 [0.36; 180.45] | 0.3773 |
| IRCCS (Bologna) | 0 | 573 | 1 | 2,093 | 0 [0; 142.14] | 1 |
| IRCCS (Pavia) | 0 | 248 | 0 | 804 | NA | NA |
| Lübeck | 0 | 569 | 0 | 264 | NA | NA |
| **Pooled (Firth)** | **24** | **72,917** | **27** | **380,473** | **2.46 [1.12; 5.56]** | **p=0.0243** |

**Supplementary Table S9.** Random-effects (REML) meta-analyses of *RAB29* p.Arg175Lys variant carriers across study groups using a grouped approach.

| Study groups | *RAB29* p.Arg175Lys with PD | Patients with PD (total) | Non-PD individuals with *RAB29* p.Arg175Lys | Non-PD individuals (total) |
| --- | --- | --- | --- | --- |
| GP2 (R12) | 16 | 52,375 | 2 | 18,857 |
| Biobanks (UK Biobank, Centogene, Tübingen, Genentech) | 4 | 13,329 | 23 | 353,120 |
| Clinical cohorts (McGill, IRCCS (Bologna), IRCCS (Pavia), Lübeck) | 4 | 7,213 | 2 | 8,496 |
| **Model** | **Odds Ratio** | **95% CI** | **P-value** | **$I^2$%** |
| Random-effects (REML) | 3.53 | 1.48; 8.44 | 0.0247 | 0 |

**Supplementary Table S10.** Rare-variant burden analysis of *RAB29*, *RAB32*, and *RAB38* in the GP2 R12 ancestry groups with ≥50% estimated statistical power.

| Ancestry | Gene | N Informative | NumVar | NumPolyVar | Rho | p-value | Variant class | FDR |
|---|---|---|---|---|---|---|---|---|
| AFR | *RAB38* | 6,244 | 47 | 45 | 0 | **0.0076** | Potentially functional | 0.1429 |
| EUR | *RAB29* | 19,539 | 284 | 206 | 0.1 | **0.0087** | Potentially functional | 0.1429 |
| EUR | *RAB29* | 19,539 | 2 | 1 | 0 | **0.0462** | Loss of function | 0.4397 |
| EUR | *RAB32* | 19,539 | 93 | 67 | 1 | 0.0533 | Potentially functional | 0.4397 |
| EAS | *RAB29* | 3,859 | 130 | 81 | 0.2 | 0.0941 | Potentially functional | 0.5409 |
| EUR | *RAB32* | 19,539 | 50 | 39 | 1 | 0.1204 | Coding variants | 0.5409 |
| EAS | *RAB29* | 3,859 | 12 | 7 | 0 | 0.1234 | Coding variants | 0.5409 |
| EUR | *RAB32* | 19,539 | 31 | 23 | 1 | 0.1311 | CADD>20 | 0.5409 |
| EAS | *RAB38* | 3,859 | 22 | 17 | 0 | 0.1678 | CADD>20 | 0.6153 |
| EAS | *RAB29* | 3,859 | 11 | 6 | 0 | 0.2565 | CADD>20 | 0.8080 |
| AFR | *RAB38* | 6,244 | 1 | 1 | 0 | 0.3522 | Loss of function | 0.8080 |
| AFR | *RAB32* | 6,244 | 12 | 11 | 1 | 0.3604 | Coding variants | 0.8080 |
| AFR | *RAB32* | 6,244 | 6 | 6 | 0.9 | 0.3847 | CADD>20 | 0.8080 |
| AFR | *RAB32* | 6,244 | 23 | 21 | 1 | 0.3926 | Potentially functional | 0.8080 |
| EUR | *RAB29* | 19,539 | 28 | 20 | 0 | 0.4122 | Coding variants | 0.8080 |
| EAS | *RAB32* | 3,859 | 11 | 9 | 0 | 0.4656 | Coding variants | 0.8080 |
| EUR | *RAB32* | 19,539 | 6 | 3 | 1 | 0.4867 | Loss of function | 0.8080 |
| AFR | *RAB38* | 6,244 | 19 | 19 | 0.5 | 0.5101 | CADD>20 | 0.8080 |
| EUR | *RAB38* | 19,539 | 2 | 1 | 0 | 0.5113 | Loss of function | 0.8080 |
| AFR | *RAB38* | 6,244 | 22 | 22 | 0 | 0.5358 | Coding variants | 0.8080 |
| EAS | *RAB32* | 3,859 | 1 | 1 | 0 | 0.5575 | Loss of function | 0.8080 |
| EAS | *RAB38* | 3,859 | 70 | 50 | 1 | 0.6005 | Potentially functional | 0.8080 |
| AFR | *RAB29* | 6,244 | 7 | 6 | 0 | 0.6163 | Coding variants | 0.8080 |
| EAS | *RAB32* | 3,859 | 31 | 27 | 0 | 0.6422 | Potentially functional | 0.8080 |
| EAS | *RAB38* | 3,859 | 28 | 19 | 0 | 0.6531 | coding_variants | 0.8080 |
| EAS | *RAB32* | 3,859 | 4 | 3 | 1 | 0.6532 | CADD>20 | 0.8080 |
| AFR | *RAB29* | 6,244 | 6 | 5 | 1 | 0.6611 | CADD>20 | 0.8080 |
| EAS | *RAB38* | 3,859 | 1 | 1 | 0 | 0.704 | Loss of function | 0.8297 |
| EUR | *RAB38* | 19,539 | 127 | 88 | 1 | 0.8421 | Potentially functional | 0.9384 |
| EUR | *RAB29* | 19,539 | 20 | 14 | 0 | 0.8531 | CADD>20 | 0.9384 |
| AFR | *RAB29* | 6,244 | 109 | 105 | 0 | 0.9171 | Potentially functional | 0.9763 |
| EUR | *RAB38* | 19,539 | 39 | 25 | 1 | 1 | Coding variants | 1 |
| EUR | *RAB38* | 19,539 | 31 | 20 | 1 | 1 | CADD>20 | 1 |

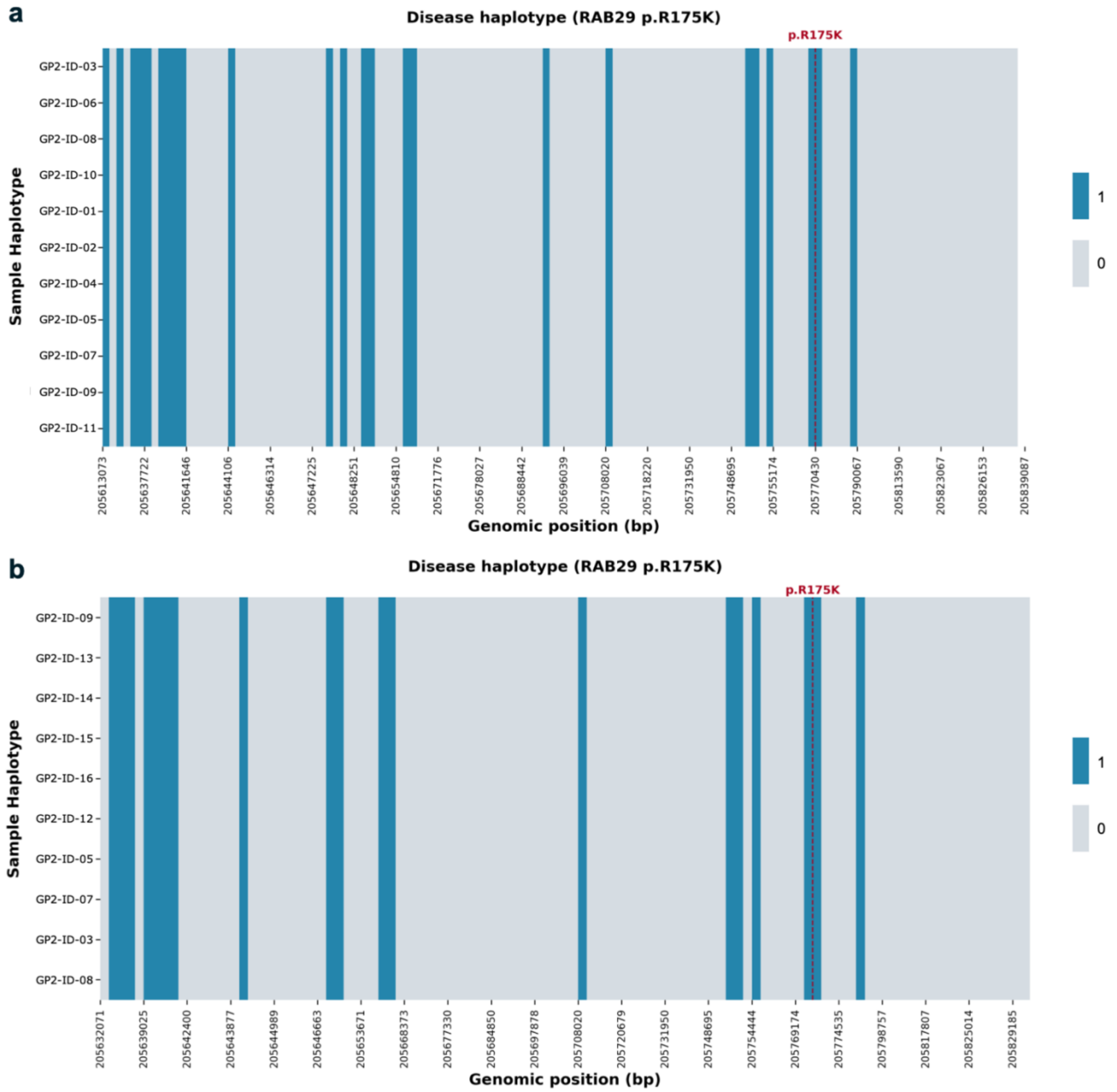


**Supplementary Figure S1.** Disease haplotype in carriers of the *RAB29* p.Arg175Lys variant in a 230kb region around the variant. (a) Depiction of the disease haplotype of *RAB29* p.Arg175Lys variant carriers with whole-genome sequencing data. (b) Depiction of the disease haplotype of *RAB29* p.Arg175Lys variant carriers with genotyping data.

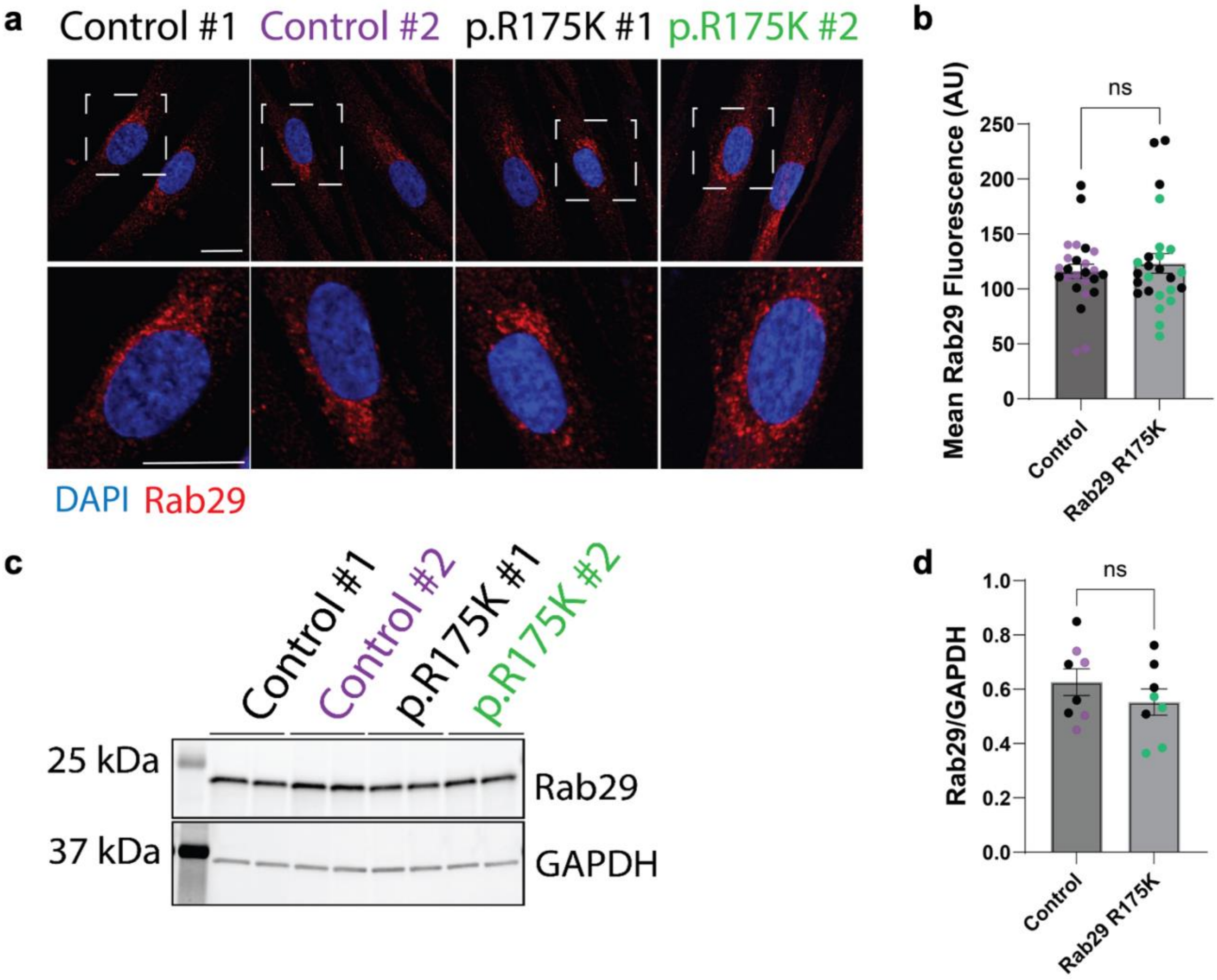



**Supplementary Figure S2.** RAB29 localization and levels in fibroblasts from *RAB29* p.Arg175Lys variant carriers and non-carriers. (a) Representative confocal microscopy images of endogenous RAB29 in non-carrier and *RAB29* p.Arg175Lys variant carrier fibroblasts cell lines. Cells are counterstained with DAPI. Scale bar=10 µm. (b) Quantification of fluorescence intensity for microscopy images presented in (a). Data presented as mean ±S.E.M and statistical significance was analyzed by students T-test. (c) Representative western blot data of RAB29 levels and GAPDH loading control from non-carrier and mutant fibroblasts cell lines. (d) Quantification of RAB29 protein analyzed in (**c**) Data presented as mean ±S.E.M.
